# Multifaceted Daily-Living Gait Reveals Age-Related Differences during Midlife and Predicts Adverse Health Outcomes

**DOI:** 10.64898/2026.12.07.26369816

**Authors:** Yonatan E. Brand, Shahram Oveisgharan, Aron S. Buchman, Or Perlman, Jeffrey M. Hausdorff

## Abstract

Wearable sensors capture multiple aspects of daily-living gait, but how these measures relate, change with age within individuals, and predict future health remains incompletely understood. We analyzed 2,519 multiday wrist recordings from 1,023 older adults in the Rush Memory and Aging Project, organizing 70 gait metrics into five facets and combining them into a Daily-Living Gait Index (DLGI). On average, all facets declined longitudinally, and the DLGI declined in 78% of participants with repeated recordings. DLGI and clinic gait-speed slopes were correlated (r = 0.76). The DLGI improved prediction of mortality and incident mobility disability beyond clinic gait speed and physical activity. In 7,502 NHANES adults with a different device, the facet structure and mortality associations were consistent, and age-related differences in most facets became pronounced by midlife. This multifaceted gait framework captures longitudinal decline, improves prediction beyond conventional measures, and reveals gait differences by midlife, well before old age.

---

Unobtrusive wearable sensors now allow prolonged continuous recordings of daily living^1^. Most real-world gait studies to date have relied on accelerometers placed on the lower back, trunk, legs, or feet^2–7^. However, for population-scale studies, the wrist has emerged as the preferred placement because it is well tolerated and supports continuous monitoring over multiple days. Large wrist accelerometry datasets now exist; for example, more than 100,000 UK Biobank participants underwent wrist accelerometry^8^, with total daily physical activity indices summarizing walking and non-walking activity^9,10^. Daily-life gait quantity (e.g., step count) and quality (e.g., gait speed) have been characterized with lower-back sensors^4–7,11^, and wrist-derived gait quality measures have recently been associated with falls, dementia and cardiovascular death^12–15^. Previous studies have characterized multiple aspects of daily-living gait, including recent work by the Mobilise-D consortium^16^, and composite measures of daily-living gait quality have also been proposed^17^. However, it is not yet clear how these different gait characteristics relate to one another, change longitudinally, and can be integrated into a broader index that predicts adverse health outcomes beyond conventional measures.

Daily living wrist studies often summarize the quantity of activity, as total daily physical activity or step counts^8–10,18–22^. These “quantity” measures do not capture gait quality (e.g., gait speed, variability) or its relation to late-life gait impairment^11^. Multiday recordings also permit characterization of higher-order properties of gait, including the shape of gait-characteristic distributions across bouts and their stability over days. Related work on activity counts has linked distributional profiles^23^ and fragmentation^24^ to mortality. Higher-order distributional characteristics of daily-living gait, particularly their day-to-day stability, have received relatively little attention in previous frameworks, although recent work has demonstrated the relevance of distributional features to age and mortality (A. Salomon, P.M. Wayne, I.-M. Lee, J.E. Buring, P.M. Rist, L.A. Lipsitz, B. Manor, R. Giladi-Bachrach, Y. Udi, E. Gazit and J.M.H., manuscript under review). Longitudinal studies have tracked within-person decline in total daily activity^18–20^ and its fragmentation^25^, but how daily-living gait quality and variability change within individuals with age is unknown. Thus, multiday continuous daily-living recordings can, at least theoretically, capture not only the quantity of walking but also gait quality, variation within and across repeated walking bouts, and the shape of their bout-level distributions.

Whether these daily-living gait facets form a structure that is consistent across cohorts and devices, whether they show distinct patterns across adulthood and within-person aging, and whether they carry information about future health beyond physical activity and clinic gait speed is largely unknown. Here, we applied ElderNet, a previously validated tool that extracts gait quality (e.g., gait speed) and quantity (e.g., step counts) measures from multiday wrist recordings^26,27^, to derive 70 gait metrics in 1,023 older adults from the Rush Memory and Aging Project (MAP). We organized these 70 measures into a framework of five gait facets: 1) gait quantity, 2) gait bout characteristics, 3) within-bout variability, 4) bout-to-bout variability, and 5) distribution shape and day-to-day variability. We also combined the facet scores into a Daily-Living Gait Index (DLGI) and examined longitudinal changes of the facets and DLGI, including their correspondence with changes in clinic gait speed. We then evaluated their associations with mortality and incident mobility disability, parkinsonism, and cognitive impairment, and whether the DLGI provided prognostic information beyond clinic gait speed, conventional activity (e.g., total daily physical activity) and mobility measures (daily step count). Finally, we applied the same framework to 7,502 adults in the National Health and Nutrition Examination Survey (NHANES)^28^ dataset to evaluate cross-cohort consistency, examine cross-sectional age-related differences across adulthood, and independently assess mortality associations.

## Results

### A framework for multiday mobility metrics

We analyzed multiday wrist accelerometry recordings from MAP (1,023 participants; mean age, 83.1 years; 75% female; 2,519 recordings; Table 1) to develop a framework for characterizing daily-living gait. Each analysis uses the participants eligible for it, so sample sizes differ between analyses and are mapped in Extended Data Fig. 1. We applied ElderNet, a self-supervised deep-learning model for wrist-based gait analysis in older adults, to identify daily-living walking bouts and estimate their gait metrics^26,27^. From each bout, we derived eight gait characteristics (walking speed, cadence, stride length, arm-swing amplitude, two measures of regularity, signal entropy and dominant stepping frequency) and summarized them across all bouts of the multiday recording, yielding 70 gait metrics (Fig. 1a–c; Supplementary Table 1).

**Figure 1.**
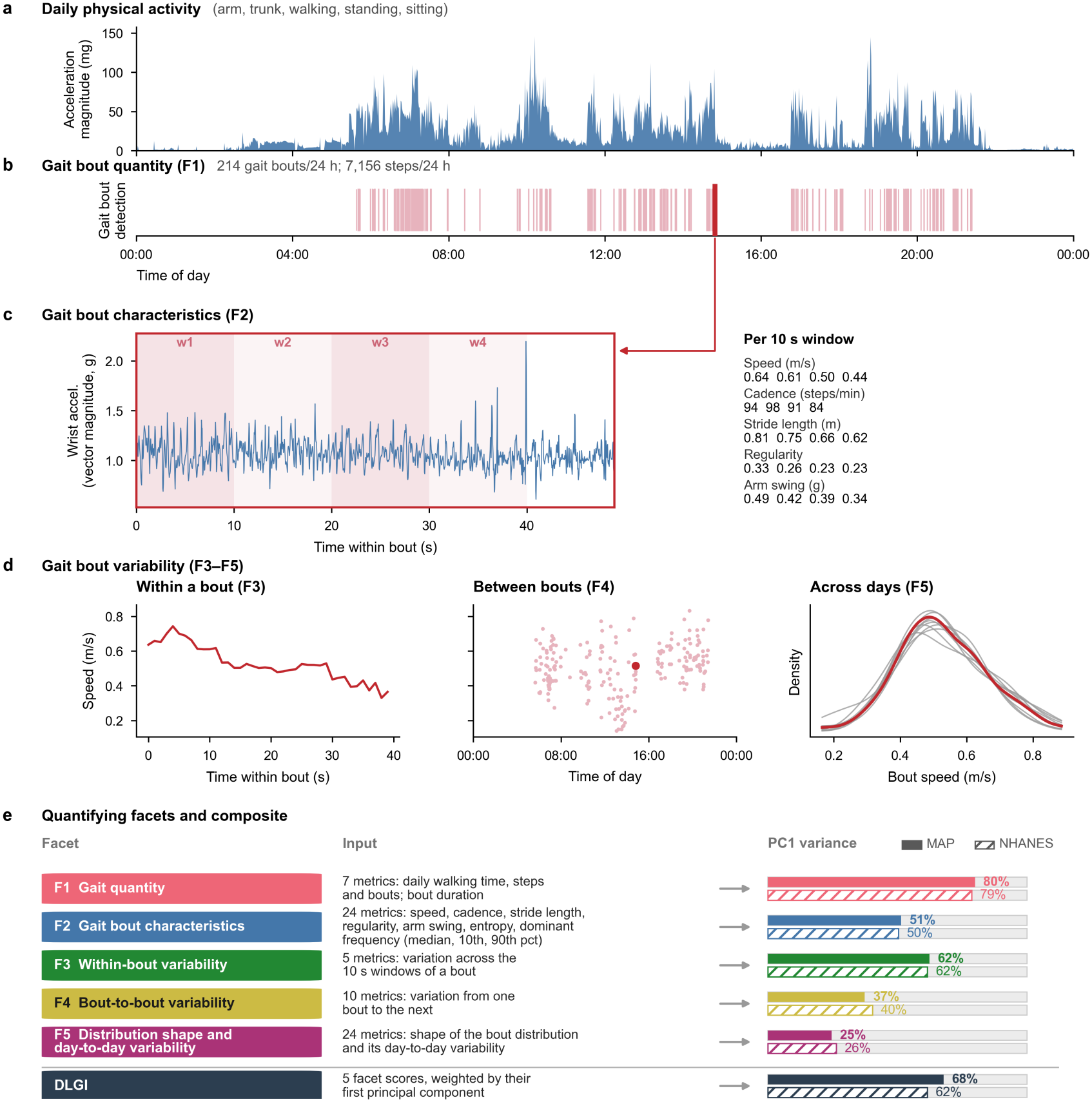
From a wrist recording to the Daily-Living Gait Index. One MAP participant’s multiday recording. a, One day of wrist acceleration magnitude (gravity removed), the total movement summarized as daily physical activity. b, Walking bouts detected in the same day by ElderNet^26^; their number, duration and steps give gait quantity (F1), and the highlighted bout is shown in c. c, Gait bout characteristics (F2) estimated for each 10 s window of that bout^27^. d, Three time scales of variation in the same participant: walking speed across the windows of one bout (F3), the speed of every bout that day (F4), and the distribution of bout speeds on each of the nine recording days (gray) and pooled (red) (F5). e, The 70 metrics were assigned a priori to five facets, each summarized by its first principal component, oriented so that higher scores indicate better function, and the five scores were combined into the DLGI. Bars show the proportion of variance each first component captures in MAP and in NHANES restricted to ages 65 and over, so that the two cohorts are compared across overlapping age ranges.

**Table 1.**
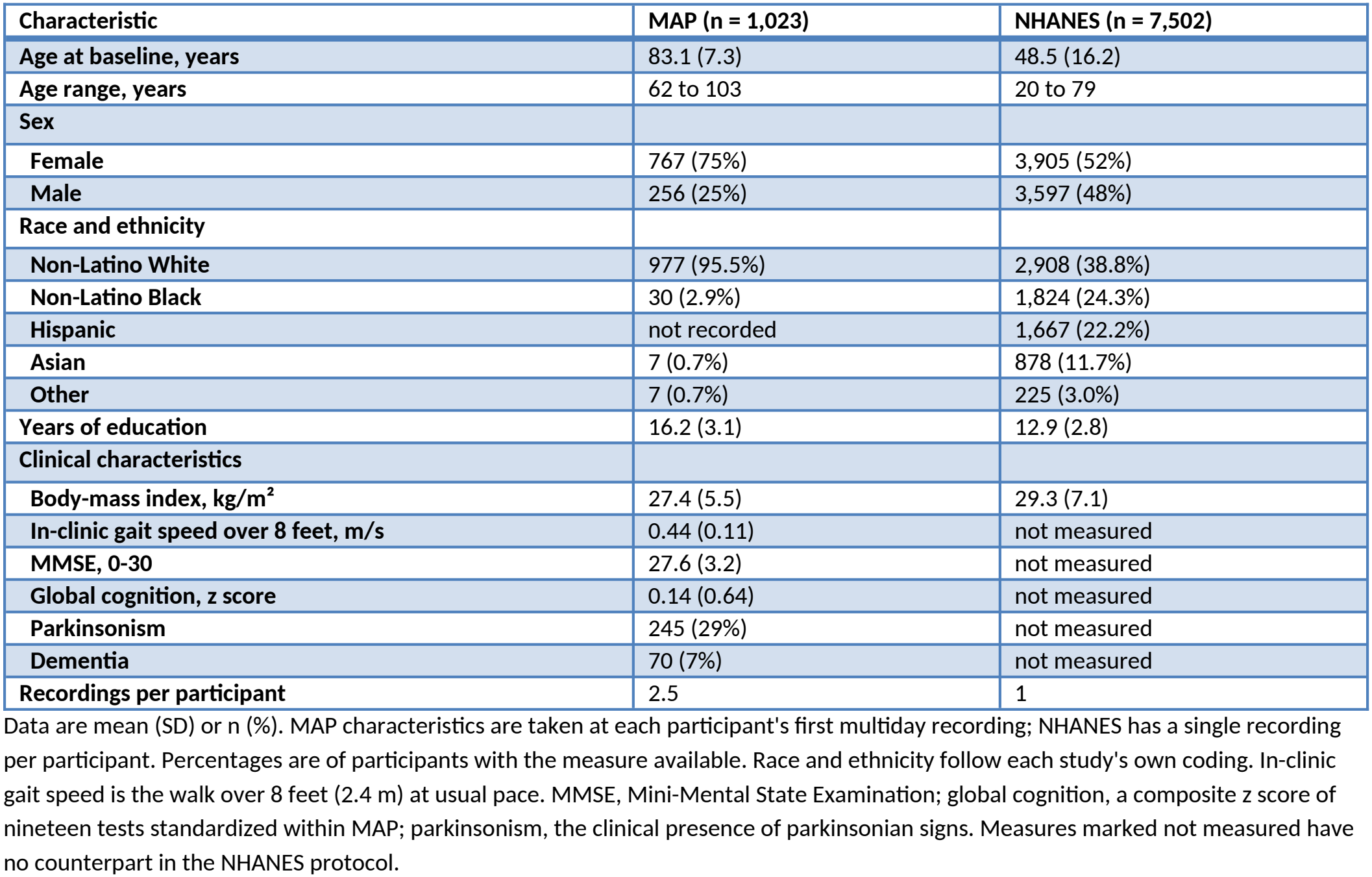
Baseline characteristics of the two cohorts.

We introduce a five-facet framework for daily-living gait, defined before any association with age or outcomes was examined (Fig. 1d,e; Supplementary Table 1). Gait quantity, gait bout characteristics, and within-bout and bout-to-bout variability build on measures from daily-life gait studies with lower-back^4,6,7,11^ and wrist^12–15^ sensors; distribution shape and day-to-day variability have been studied less. Gait quantity (F1) describes how much a person walks: daily walking time, steps, and bouts. Gait bout characteristics (F2) describe how they usually walk: the median and the slow and fast ends of each gait characteristic across bouts. The other three facets describe how walking varies, at three time scales. Within-bout variability (F3) is fluctuation inside a single walk, such as speeding up and slowing down along a corridor. Bout-to-bout variability (F4) is how much one walk differs from the next, such as a brisk walk outdoors versus a slow walk around the kitchen. Distribution shape and day-to-day variability (F5) is the shape of the whole distribution of a person’s walks and whether that shape holds from day to day, such as walking that splits into separate slow and fast modes rather than varying around one typical pace. The framework was similar in NHANES with a different device (loading congruence 0.89–1.00; Supplementary Table 2).

Each facet was then summarized by a single score, its first principal component, oriented so that higher values indicate better function. A facet is therefore a conceptual family of metrics, and its score is the dominant pattern those metrics share. This score captured 80% of the variance for gait quantity and 25% for distribution shape and day-to-day variability, whose metrics describe several distinct aspects of distribution shape (Fig. 1e; Supplementary Table 2).

The five facet scores were intercorrelated (mean r = 0.59; Extended Data Fig. 2), so we also summarized what they share in one composite, the DLGI. It is a weighted mean of the five scores, with weights given by their first principal component, which captured 68% of their variance in MAP. The facets show which aspects of gait differ between people; the DLGI summarizes overall daily-living gait. The same recordings also yielded total daily physical activity, derived from the whole signal rather than from detected walking, which we used as a comparator (Supplementary Table 1). Gait facets correlated with total daily physical activity at r = 0.23–0.56 (Extended Data Fig. 2).

### The facet structure is similar in NHANES

We applied the same pipeline to 7,502 NHANES adults aged 20–79 years, recorded with a different wrist accelerometer. At ages 65 and over, the proportion of variance explained by each facet’s first principal component was broadly similar in MAP and NHANES (Fig. 1e; Supplementary Table 2). The MAP-derived representation also transferred closely to NHANES: applying the MAP loadings unchanged yielded loading congruence of 0.89–1.00 across the five facets and 1.00 for the DLGI weights, with resulting scores highly correlated with those derived within NHANES (r = 0.95–1.00; Supplementary Table 2). The mean correlation among gait facets was comparable between cohorts (0.52 in NHANES participants aged 65 and over versus 0.59 in MAP; Extended Data Fig. 2).

### Age and sex associations across the facets

Every facet was associated with age, most strongly gait bout characteristics (Extended Data Fig. 3). Sex differences were largest for gait quantity, on which men scored 0.48 SD higher than women (*P* < 0.001). Age-by-sex interactions reached significance only for within-bout and bout-to-bout variability (*P* = 0.04 and *P* = 0.049); in both, the correlation with age was weaker in men (−0.13 and −0.10) than in women (−0.28 and −0.24).

### Every facet declines within individuals

Within-person change was estimated from the repeated MAP recordings with random-slope linear mixed models, in baseline standard deviation units. Every facet declined within person on average (Fig. 2, Extended Data Table 1). Annual slopes ranged from −0.142 SD per year for gait bout characteristics and distribution shape and day-to-day variability to −0.122 SD per year for bout-to-bout variability. The DLGI declined at −0.163 SD per year. Among the 648 participants with repeated recordings, 78% had a negative individual slope for the DLGI and 68–79% for each facet; 36% declined on all five facets, 59% on at least four and 2% on none (Supplementary Table 3). Proportions were higher among the 384 participants with three or more recordings (DLGI 85%; all five facets 46%). Person-specific slopes from the mixed models, which shrink towards the group mean, were negative in 98% of participants for the DLGI. Trajectories of the individual metrics are shown in Extended Data Fig. 4.

**Figure 2.**
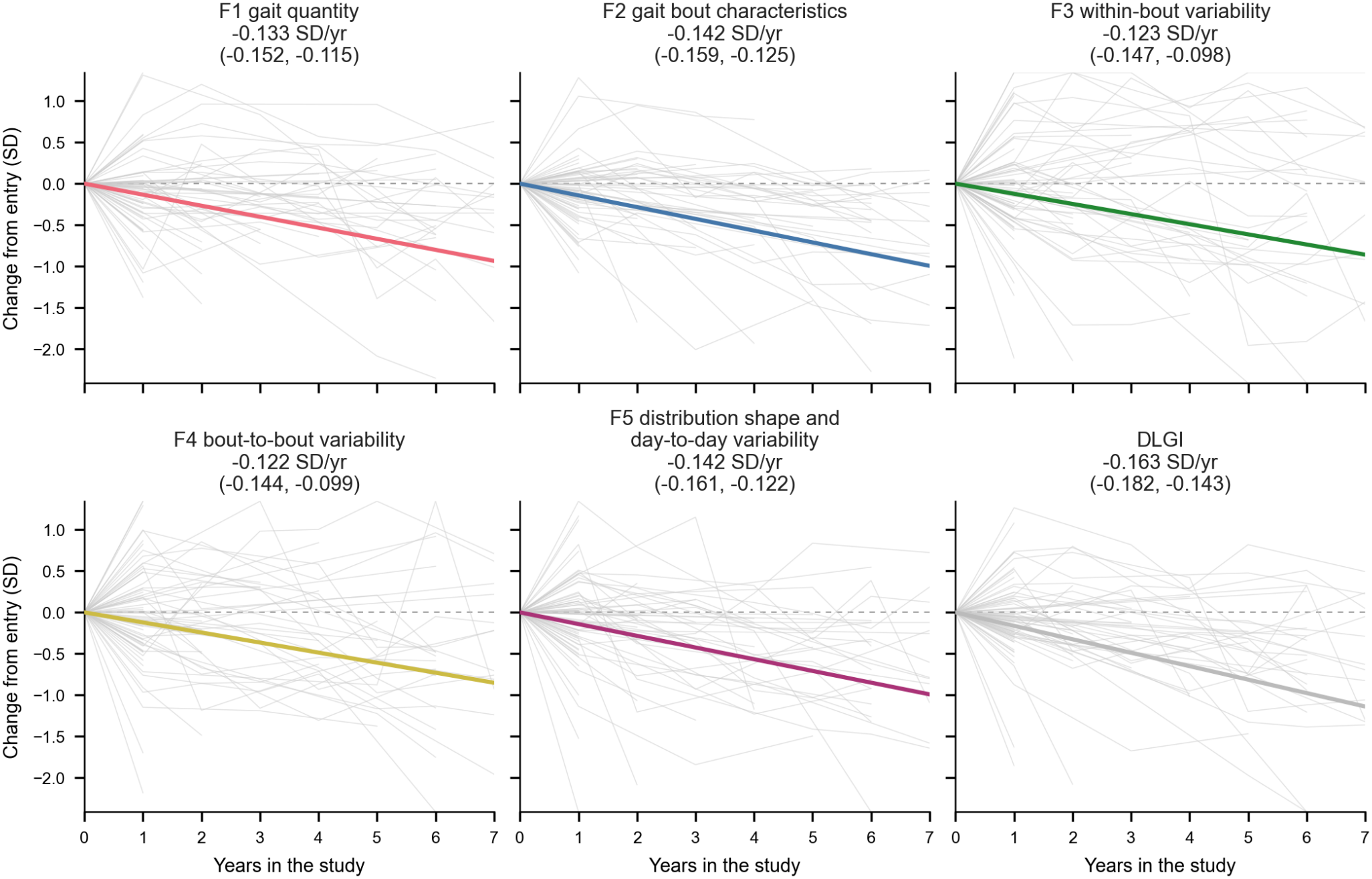
Within-person aging of daily-living gait in MAP. Gray lines represent 70 randomly selected participants with two or more recordings, referenced to their first recording; colored lines show average within-person trajectories from random-slope mixed-effects models adjusted for sex, education, device, valid wear days and recording season. These are linear fits; the modest acceleration reported in the text is a separate quadratic term, quantified in Extended Data Table 1. Annotations give slopes in baseline SD units per year with 95% confidence intervals. Panels show the five gait facets and the DLGI, which is their weighted mean. Slopes for every measure are given in Extended Data Table 1.

Within-person decline was close to linear, with modest acceleration in gait quantity, within-bout variability and the DLGI (Extended Data Table 1). Older participants declined faster on every facet, whereas rates of change were unrelated to sex and, apart from within-bout variability, to education (Supplementary Fig. 1). In an exploratory analysis, much of each facet’s decline was shared with the others: adjusting for concurrent change in the other four attenuated the slopes by at least half, leaving a smaller independent decline in four of the five facets and none in within-bout variability (Supplementary Table 4).

### Daily-living mobility and adverse health outcomes in MAP

All five gait facets were associated with lower all-cause mortality in MAP after adjustment for age, sex, education, and recording characteristics (Table 2). The DLGI was among the strongest mortality associations and improved cross-validated discrimination beyond the covariate model, increasing Harrell’s c from 0.74 to 0.78 (*P* < 0.001; Supplementary Table 5). Among MAP participants free of each outcome at baseline, daily-living gait facets were associated with subsequent parkinsonism, mobility disability and cognitive impairment (Table 2). Gait bout characteristics showed the strongest association with incident parkinsonism, distribution shape and day-to-day variability with incident mobility disability, and both with incident cognitive impairment. Gait quantity and within-bout variability were not associated with incident parkinsonism, whereas all five facets were associated with incident mobility disability after correction for multiple comparisons. Cross-validated discrimination improved for mobility disability, but not for parkinsonism or cognitive impairment (Supplementary Table 5). Physical activity was associated with all three incident outcomes (Table 2).

**Table 2.** Baseline daily-living gait and adverse health outcomes in MAP.

| **Measure** | **All-cause mortality (n = 927, 305 deaths)** | **Incident parkinsonism (n = 430, 196 cases)** | **Incident mobility disability (n = 504, 235 cases)** | **Incident cognitive impairment (n = 628, 157 cases)** |
|---|---|---|---|---|
| **F1 gait quantity** | 0.57 (0.50–0.66)* | 0.92 (0.78–1.10) | 0.76 (0.66–0.88)* | 0.95 (0.79–1.15) |
| **F2 gait bout characteristics** | 0.59 (0.52–0.67)* | 0.61 (0.52–0.72)* | 0.64 (0.56–0.74)* | 0.73 (0.61–0.87)* |
| **F3 within-bout variability** | 0.69 (0.61–0.78)* | 0.88 (0.75–1.03) | 0.80 (0.70–0.92)* | 0.87 (0.74–1.02) |
| **F4 bout-to-bout variability** | 0.66 (0.58–0.74)* | 0.77 (0.66–0.91)* | 0.71 (0.62–0.81)* | 0.89 (0.75–1.05) |
| **F5 distribution shape and day-to-day variability** | 0.58 (0.52–0.66)* | 0.66 (0.56–0.77)* | 0.63 (0.54–0.72)* | 0.74 (0.62–0.87)* |
| **DLGI** | 0.54 (0.48–0.62)* | 0.71 (0.61–0.83)* | 0.63 (0.55–0.72)* | 0.78 (0.66–0.93)* |
| **Physical activity** | 0.69 (0.59–0.79)* | 0.77 (0.65–0.92)* | 0.72 (0.62–0.84)* | 0.81 (0.66–0.98)* |

Hazard ratios are per 1-SD higher score, with 95% confidence intervals, from Cox models adjusted for age, sex, education, valid wear days, recording season and accelerometer device. All-cause mortality is modeled in all participants with follow-up; each incident outcome is modeled among those free of it at baseline and is dated at the first qualifying annual evaluation, confirmed at the subsequent evaluation unless it was the participant's final evaluation. Values below 1 indicate lower risk with better function. Every column is fitted on the same participants, those scorable on the five gait facets, physical activity and the DLGI, so the hazard ratios are directly comparable within a column. \* denotes BH-FDR q < 0.05 across all 28 tests in this table. Cross-validated discrimination is given in Supplementary Table 5.

### Daily-living gait improves prediction beyond clinic gait speed and physical activity

Daily-living gait was related to, but not interchangeable with, clinic gait speed. In the 945 participants of the first-recording sample who also completed the usual-pace 8-ft walk, the DLGI correlated with clinic gait speed at r = 0.60, and the individual facets at r = 0.39–0.60 (Supplementary Table 6). The two measures also declined together, at similar average rates (−0.17 and −0.16 SD per year), and participants who declined faster on one also declined faster on the other (correlation of person-specific rates of decline in a bivariate mixed-effects model, r = 0.76, 95% CI 0.62–0.90). For prediction, each measure was added to a Cox model already containing the other (Fig. 3; Supplementary Table 7). Adding the DLGI to clinic gait speed improved cross-validated discrimination of all-cause mortality (Δc = 0.02, *P* = 0.004) and incident mobility disability (Δc = 0.03, *P* = 0.004), and improved overall prediction accuracy for mortality, with a borderline gain for mobility disability, with calibration preserved (Extended Data Table 2). Clinic gait speed did not significantly improve cross-validated discrimination beyond the DLGI for any outcome, although it retained independent associations with mobility disability and cognitive impairment. For incident parkinsonism, the DLGI remained associated with risk after adjustment for clinic gait speed (hazard ratio 0.80, *P* = 0.02), whereas clinic gait speed was no longer significant after adjustment for the DLGI (*P* = 0.06). Replacing the DLGI with the five facet scores, or with all daily-living gait features in elastic-net or gradient-boosted survival models, did not improve prediction of mortality or mobility disability (Supplementary Table 8).

**Figure 3.**
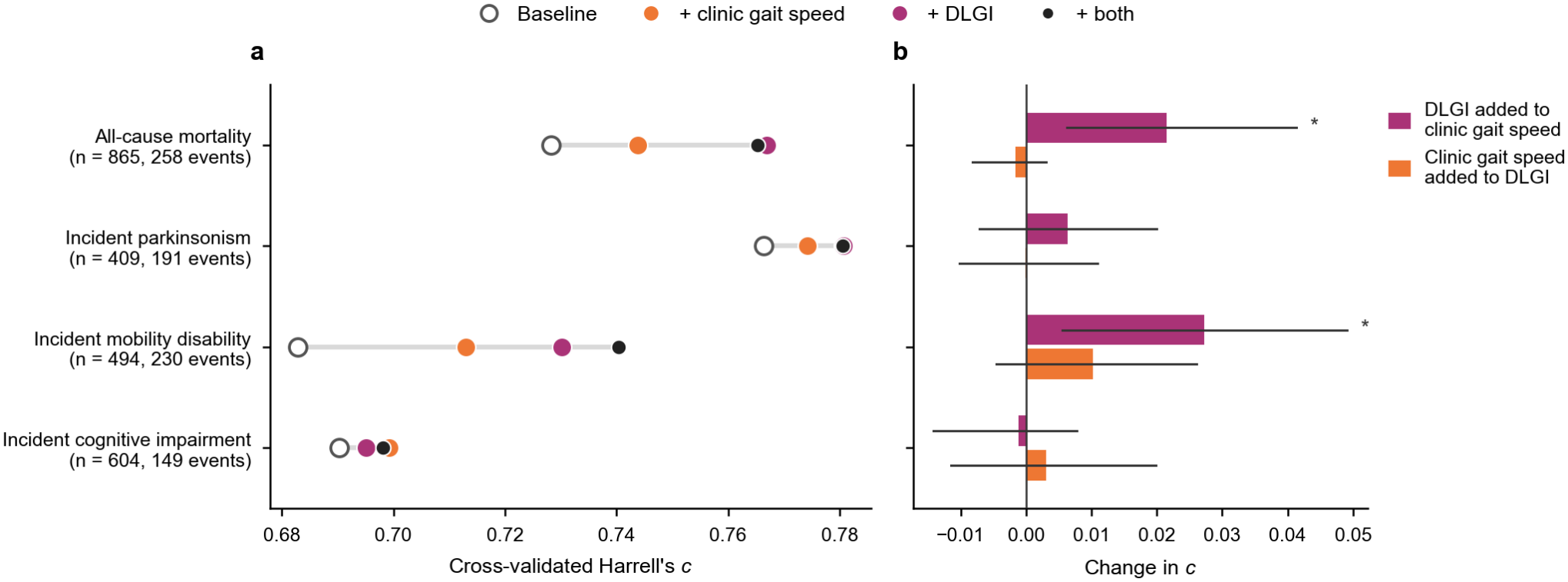
Daily-living gait improves prediction of mortality and mobility disability beyond clinic gait speed. Four Cox models in participants with both measures at baseline: baseline covariates alone, plus clinic gait speed, plus the Daily-Living Gait Index (DLGI), or plus both. **a,** Cross-validated Harrell’s c (20 repeats of five-fold cross-validation). **b,** Change in c when the DLGI is added to a model containing clinic gait speed, and when clinic gait speed is added to a model containing the DLGI, with 95% confidence intervals from 500 participant bootstrap replicates that rerun the whole pipeline. Facet scores, DLGI weights and standardization were re-estimated within each training fold. * q < 0.05, Benjamini–Hochberg corrected across eight comparisons. Baseline covariates were age, sex, education, recording season, valid wear days and accelerometer device. Clinic gait speed is the usual-pace 8-ft walk.

Daily-living gait also improved prediction beyond physical activity. In models entering total daily physical activity and gait quantity first, the remaining gait facets improved model fit for all four outcomes and discrimination for mortality and incident mobility disability (Supplementary Table 9). The DLGI likewise improved discrimination of mortality and mobility disability beyond total daily physical activity, gait quantity and daily step count; none of these measures improved discrimination beyond the DLGI (Extended Data Table 2).

### Age-related patterns and mortality associations in NHANES

Men scored higher than women on gait quantity in both cohorts (age-adjusted difference 0.50 SD in MAP and 0.60 SD in NHANES) and on the DLGI (0.35 and 0.20 SD), whereas differences in the other facets were smaller and less consistent across cohorts (at most 0.32 SD), and age gradients were largely similar in men and women (Extended Data Fig. 3). Cross-sectional age gradients in NHANES participants aged 65 to 79 ranked the five gait facets in a similar order to those in MAP (Spearman ρ = 0.70), with gait bout characteristics declining most steeply in both cohorts (Extended Data Fig. 5).

Across the broader NHANES adult age range, the five facets tended to decline with age, and they showed distinct cross-sectional age trajectories (Fig. 4; Supplementary Fig. 2). Segmented regression identified changes in age gradients in the early fifties for gait bout characteristics, distribution shape and day-to-day variability, and the DLGI, and at 57 years for gait quantity (Extended Data Table 3). Gait quantity increased during earlier adulthood before declining at older ages, whereas the other facets generally showed increasingly negative age gradients. Within-bout variability exhibited a later breakpoint, while bout-to-bout variability had no clearly identifiable breakpoint. Beyond the estimated breakpoints, age gradients were steepest for gait bout characteristics, distribution shape and day-to-day variability, and the DLGI, and shallower for gait quantity. However, no differences in breakpoint ages between facets or between men and women survived correction for multiple comparisons, and estimates were imprecise where changes in slope were small (Extended Data Table 3 and Supplementary Table 10).

**Figure 4.**
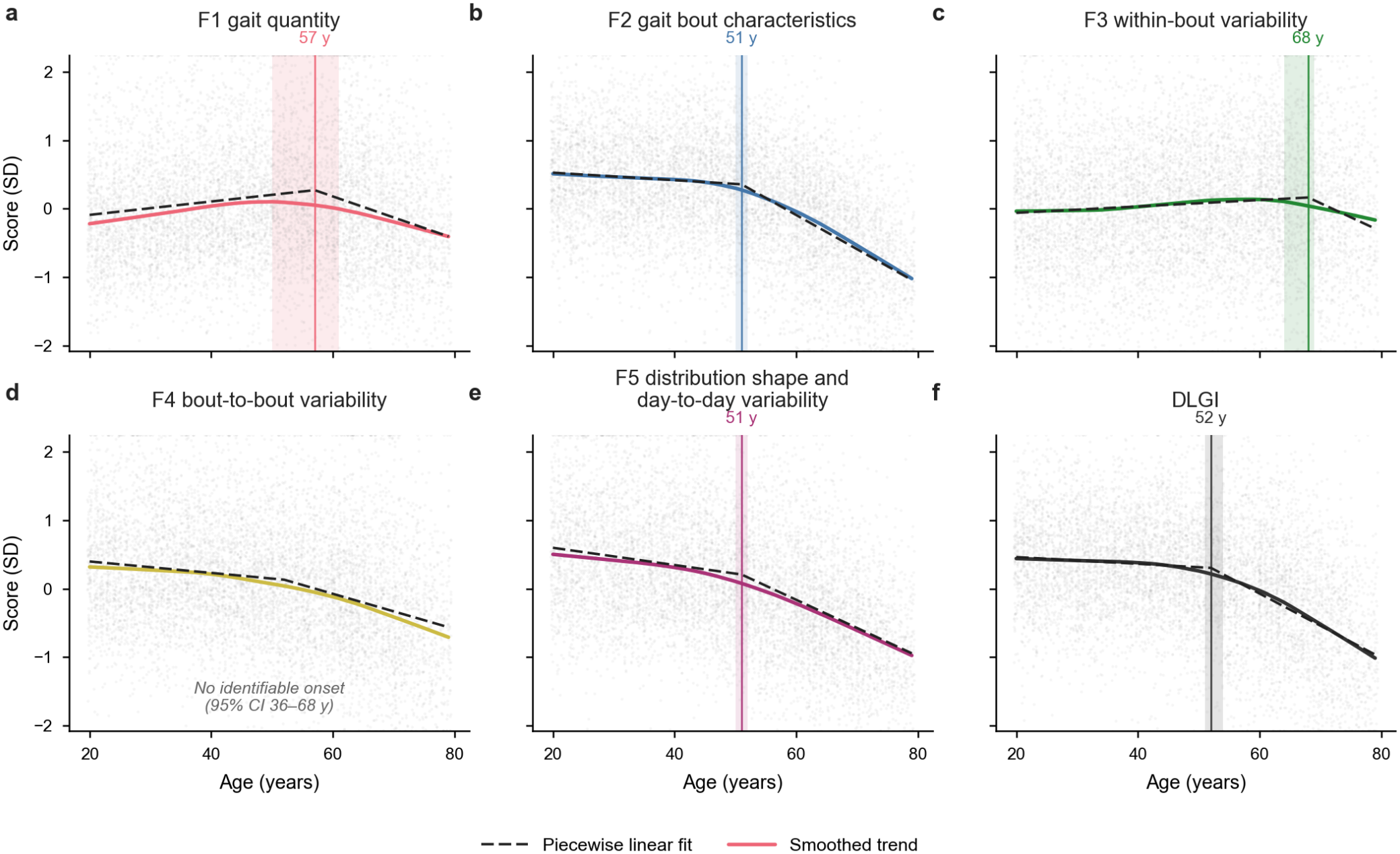
Age-related trajectories of daily-living gait across adulthood. Cross-sectional trajectories of the five gait facets and DLGI in 7,502 NHANES adults aged 20–79 years, adjusted for sex, education and wear days. Gray points show individual participants. Solid lines show smoothed trajectories and dashed lines segmented-regression fits; vertical lines and shading indicate estimated breakpoints and bootstrap 95% confidence intervals. Breakpoints are shown only when identifiable. Higher scores indicate better function. Full estimates are provided in Extended Data Table 3.

The associations with all-cause mortality were also observed in 4,180 NHANES participants aged 50 years and older, including 727 deaths (Table 3). All five gait facets were associated with lower mortality, with every association surviving correction for multiple comparisons. The DLGI was among the strongest associations (hazard ratio per 1-SD higher score, 0.47; 95% CI, 0.41–0.53). The DLGI improved cross-validated mortality discrimination, increasing Harrell’s c from 0.75 to 0.79 (Supplementary Table 5), although the relative strength of individual facets differed between cohorts. Associations for physical activity are reported in Table 3.

**Table 3.** Baseline daily-living gait and all-cause mortality in NHANES participants aged 50 and over.

| **Measure** | **NHANES (n = 4,180, 727 deaths)** |
|---|---|
| **F1 gait quantity** | 0.54 (0.45–0.65)* |
| **F2 gait bout characteristics** | 0.45 (0.41–0.49)* |
| **F3 within-bout variability** | 0.70 (0.61–0.80)* |
| **F4 bout-to-bout variability** | 0.66 (0.56–0.76)* |
| **F5 distribution shape and day-to-day variability** | 0.63 (0.55–0.71)* |
| **DLGI** | 0.47 (0.41–0.53)* |
| **Physical activity** | 0.44 (0.37–0.53)* |

Hazard ratios are per 1-SD higher score, with 95% confidence intervals, from Cox models adjusted for age, sex, education, valid wear days and recording season, and accounting for the NHANES survey design. Values below 1 indicate lower mortality risk with better function. Every row is fitted on the same participants. \* denotes BH-FDR q < 0.05 across the seven tests in this table. Cross-validated discrimination is given in Supplementary Table 5.

### Super-movers show preserved gait across multiple facets

Verghese and colleagues recently proposed super-movers, adults aged 80 years or older with exceptionally fast walking for their age, as a phenotype of healthy aging^29^. Among 710 MAP participants aged ≥80 years without dementia, 41 met the super-mover criterion, defined here as in-clinic walking speed at least 1.5 SD above the age- and sex-expected value. Compared to the non-super-movers, super-movers showed significantly better performance in all five gait facets and the DLGI (all *P* ≤ 0.005). The advantage extended beyond gait bout characteristics (0.48 SD) to within-bout and bout-to-bout variability (0.52 and 0.53 SD) and was largest for distribution shape and day-to-day variability (0.63 SD); the DLGI differed by 0.64 SD (Extended Data Fig. 6; Supplementary Table 11). Rates of change did not differ significantly (all *P* ≥ 0.08), although the small group limited power.

### Sensitivity analyses

Sensitivity analyses gave similar results under five alternative specifications. Retaining enough principal components to explain 80% of the variance within each facet changed cross-validated Harrell’s c by at most 0.023 across adverse health outcomes, most for incident mobility disability (Supplementary Table 12). Facet scores built with equal weights in place of principal component loadings correlated at r = 0.98–1.00 with the primary scores and changed within-person slopes by at most 0.01 SD per year and mortality hazard ratios by at most 0.02; second principal components also declined within person, more slowly than the first (−0.03 to −0.06 SD per year; −0.10 for bout-to-bout variability), and were weakly or not associated with mortality (hazard ratios 0.83–1.01; Supplementary Table 13). Refitting the longitudinal models in the 648 participants with two or more recordings shifted annual slopes by no more than 0.01 SD per year, against primary slopes of −0.12 to −0.16 SD per year (Supplementary Table 14). Counting incident outcomes at the first qualifying evaluation without requiring confirmation at the next evaluation increased case counts by 15% to 21% and changed no hazard ratio by more than 0.08, against hazard ratios of 0.61 to 0.95 (Supplementary Table 15). In NHANES, further adjustment of the age trajectories for height and body-mass index left breakpoints and post-breakpoint slopes essentially unchanged; additional adjustment for the number of prescription medications, itself a marker of age-related morbidity, attenuated the overall age gradients by 16% to 33% but shifted breakpoints by at most 5 years (Extended Data Table 3).

## Discussion

Daily-living gait is a multifaceted construct whose components show distinct age-related patterns and associations with subsequent health. By capturing gait quantity, quality, variability and distributional organization, the framework provides information beyond conventional activity summaries. The consistency of the facet structure across MAP and NHANES, despite differences in population and wrist-sensor platform, supports its generalizability (Fig. 1). In both cohorts, the DLGI from a single multiday recording improved cross-validated mortality discrimination beyond demographic and recording covariates.

The division of daily-living gait into facets builds on earlier work. In laboratory studies, principal component and factor analyses of spatiotemporal gait parameters have resolved gait into partly independent domains, such as pace, rhythm, variability, asymmetry and postural control, which relate differently to age, cognition and neurological disease^30–32^. Real-world gait recorded with lower-back sensors has been described in similar domains^6,7,33^, and the Mobilise-D consortium recently standardized the aggregation of bout-level measures into outcomes of walking volume and pattern and of pace, rhythm and bout-to-bout variability^34^. On the wrist, the Watch Walk biomarkers in UK Biobank capture walking speed, quality, quantity and the distribution of walking bout durations^12,35^. Recent findings from the Women’s Health Study further suggest that higher-order distributional characteristics of daily-living gait provide age-related information beyond conventional measures of gait performance, with modest additional associations with mortality (Salomon et al., manuscript under review). The present facets mirror these domains: gait quantity corresponds to volume and pattern, gait bout characteristics span pace and rhythm, and the two variability facets separate variation within and across bouts. Building on these earlier approaches, the present study integrates wrist-derived gait measures into five conceptually defined, empirically scored facets (Table 2) and combines them into a single DLGI. It extends previous work by examining longitudinal changes in these measures, demonstrating their prognostic value, and evaluating the consistency of the scoring framework and mortality associations in an independent cohort assessed with a different wrist sensor. The framework also incorporates higher-order properties of the distributions of gait characteristics across bouts and their day-to-day stability.

The five facets were not equally informative. Gait bout characteristics carried the strongest association with incident parkinsonism and distribution shape and day-to-day variability with incident mobility disability, whereas gait quantity was not associated with incident parkinsonism (Table 2). Thus, different facets of daily-living gait capture complementary manifestations of aging, and how walking varies and is distributed carries information that gait quantity alone does not. This extends prior observations that distributional and fragmentation features of overall activity are associated with mortality^23,24^ by showing that organization specifically within daily-living gait is related to multiple subsequent clinical outcomes. Such features require repeated observation of walking bouts over extended periods and are largely inaccessible to brief supervised gait assessments.

Clinic gait speed is standardized and predicts survival^36^, but it reflects what a person can do under supervision rather than what they do in daily life: in older adults, more than half of daily-living walking bouts are slower or more variable than the same person’s laboratory walking^37^, and laboratory gait speed explains only about 18% of the variance in daily-living gait speed^38^. The gait facets also improved model fit when entered after physical activity and gait quantity, and distribution shape and day-to-day variability retained a nominal association with mortality when entered last (*P* = 0.04, q = 0.15; Supplementary Table 9). Modeling the five facets separately did not detectably improve cross-validated discrimination beyond the DLGI, suggesting that much of the prognostic information is retained in a single composite, while the facets show which aspects of gait carry it.

Adding the DLGI to clinic gait speed improved discrimination (q < 0.05) for mortality and mobility disability and overall risk accuracy for mortality, with calibration preserved but no clear gain in decision-curve net benefit (Extended Data Table 2). Clinic gait speed did not significantly improve mortality discrimination beyond the DLGI. These findings extend recent observations from the Whitehall II cohort, in which wrist-derived walking cadence and clinic gait speed showed comparable associations with mortality^39^. The DLGI also improved prediction beyond total daily physical activity (Extended Data Table 2). Super-movers, selected by clinic walking speed, also differed in the variability and distributional structure of daily-living gait, suggesting a broader phenotype of exceptional mobility. Consistent with Verghese and colleagues^29^, their advantage appeared to reflect a higher attained level rather than slower decline, although the small group (n = 41) limited power.

In MAP, all five facets and the DLGI declined within individuals on average (Fig. 2), and 78% of participants with repeated recordings showed declining DLGI scores. Person-specific rates of DLGI and clinic gait-speed decline were correlated (r = 0.76), supporting the index’s longitudinal validity. Despite similar average decline rates, the facets’ distinct clinical associations suggest that they capture partially complementary aspects of gait deterioration.

The gait facets showed distinct cross-sectional age trajectories in NHANES (Fig. 4). Gait quantity increased through earlier adulthood before declining, consistent with previous NHANES step-count analyses^21^. Wrist-derived walking speed, step count and step regularity likewise decrease with age from midlife in UK Biobank^35^, and slower gait speed at age 45 has been associated with accelerated biological aging, poorer physical function and poorer brain health^40^. Although NHANES breakpoints cannot establish the onset of within-person decline, several facets showed age-related differences by midlife, well before the ages typically targeted by geriatric mobility assessment. These findings suggest that multidimensional gait assessment may be informative earlier in adulthood. Longitudinal studies beginning in earlier adulthood are needed to establish whether these differences reflect within-person changes and whether such measures can identify individuals who might benefit from preventive interventions.

Despite differences in device, wear protocol, age range, and population, similar findings in NHANES support the generalizability of the framework. The multifaceted composite behaved more consistently across cohorts, whereas the relative strength of individual facets differed, arguing against any single gait characteristic as a universal marker of mortality risk. This cross-platform support is particularly relevant because large population studies increasingly contain multi-day wrist-accelerometry recordings that have primarily been analyzed as total physical activity or step counts^8–10,18–20^. The present findings, together with wrist-derived gait biomarkers in UK Biobank^12,15^, suggest that these existing recordings may support substantially richer phenotyping of daily-living gait.

The relative prognostic value of daily-living gait and clinic gait speed also differed by outcome. Although several gait facets and the DLGI were associated with incident cognitive impairment, they provided little additional information beyond clinic gait speed, suggesting that standardized gait performance and habitual daily-living gait may capture partly different aspects of neurological function. By contrast, for incident parkinsonism, the DLGI remained associated with risk beyond clinic gait speed, whereas clinic gait speed added no significant information beyond the DLGI (Supplementary Table 7). There are many possible ways to combine the 70 gait metrics into a single score; the DLGI was developed as a general summary measure, without reference to specific clinical outcomes. Future studies could examine whether outcome-specific combinations and weighting of the five facets improve prediction of cognitive impairment and other clinical outcomes.

This study has several limitations. The age breakpoints estimated in NHANES are cross-sectional and may reflect cohort or period effects rather than within-person transitions; they were also imprecise, no difference between facets survived correction, and they are best read as summaries of where the smooth trajectories steepen rather than as distinct ages of onset. Because ElderNet was developed in older adults, age-related differences in its accuracy could also contribute to the NHANES gradients, although its gait estimates have been validated in young adults and older adults. When adults under 40 were excluded, breakpoints moved by at most one year for every facet with an identifiable breakpoint except gait quantity. Conversely, longitudinal recordings were available only in MAP, whose participants were aged 62 years and older, precluding direct identification of when gait decline begins earlier in adulthood. The five-facet organization was specified a priori as a conceptual framework rather than derived from biological mechanisms, and its replication in further cohorts is needed. Each facet score summarizes the dominant shared signal of its metrics rather than the whole facet, and the first component captured less variance in some facets than others (25% for distribution shape and day-to-day variability against 80% for gait quantity), so associations for less completely summarized facets may be underestimated. Still, retaining additional components made little difference to discrimination (Supplementary Table 12), and second components were weakly associated with mortality, although that of bout-to-bout variability declined nearly as fast as the first (Supplementary Table 13).

In NHANES, prospective associations could be examined only for mortality, because NHANES did not provide comparable longitudinal clinical outcomes. The cohorts also differed substantially in demographic composition and sampling, limiting assumptions of direct population generalizability. In addition, the proportional-hazards assumption was violated in many survival models; re-estimated by follow-up period, associations were strongest early and attenuated later without significant reversal, and for mortality, all facets except within-bout variability remained associated beyond five years (Supplementary Table 16). Finally, preclinical disease may alter gait years before clinical diagnosis. The observed associations therefore establish prognostic relationships but do not demonstrate that gait abnormalities cause the subsequent outcomes. The present study also has several strengths, including the sample size of both cohorts, repeated multiday recordings in MAP, prospective ascertainment of multiple clinical outcomes, and consistent findings of the framework in an independent population recorded using a different wrist accelerometer.

In summary, daily-living gait captured from wrist accelerometry is multifaceted, with distinct facets that differ in their age-related trajectories and clinical associations. Age-related differences in several facets were evident by midlife, while in later life these measures declined within individuals and predicted adverse health outcomes. Much of their shared prognostic information could be summarized parsimoniously in a single DLGI. This framework enables multiday wrist recordings already collected at population scale to move beyond activity volume toward a richer phenotype of mobility aging across adulthood and future health.

## Methods

### Study populations

This observational study was reported according to the STROBE guidelines^41^, with reporting of prognostic prediction analyses guided by the TRIPOD+AI recommendations^42^. The MAP is an ongoing clinical-pathologic cohort study of aging that enrolls older adults without known dementia from retirement communities, subsidized housing and social service agencies across the Chicago metropolitan area^43,44^. Participants entering each analysis are shown in Extended Data Fig. 1. Participants undergo annual clinical evaluation and agree to brain donation at death. The present analyses include the 1,023 MAP participants with at least one valid multiday wrist accelerometer recording, contributing 2,519 recordings in total (mean 2.46 per participant, maximum 8; 656 participants contributed two or more, 648 of whom were scorable on every wrist-derived measure and entered the longitudinal analyses). In the mortality analysis (n = 927), participants were followed for a median of 4.4 years (IQR 2.0–7.0) after their first recording. No formal sample-size calculation was performed; all eligible participants in each cohort were included. All participants gave written informed consent and signed an Anatomic Gift Act. The study was approved by the Institutional Review Board of Rush University Medical Center (protocol L86121802). MAP recordings were collected between January 2018 and April 2026, with a GENEActiv from 2018 to 2020 and an Axivity AX3 from 2020 onward. Device is therefore partly confounded with recruitment era and is adjusted for in every analysis of the wrist measures.

The NHANES is a continuous survey that uses a complex, stratified, multistage probability sampling design to obtain a nationally representative sample of the civilian, noninstitutionalized U.S. population. It is conducted by the National Center for Health Statistics (NCHS)^28^. The 2011-2012 and 2013-2014 cycles included a physical activity monitor component in which participants aged 3 years and older wore an ActiGraph GT3X+ accelerometer on the non-dominant wrist continuously for up to nine days, recording triaxial acceleration at 80 Hz. We used the raw signal rather than the released minute-level summaries. Of 8,696 participants with a downloadable raw recording merged to the analytic variables, 8,082 had at least three valid wear days and 8,075 had complete covariates; the lifespan analyses were restricted to the 7,540 aged 20 to 79 years, because NHANES top-codes age at 80. Of these, 7,502 carried a complete set of measure scores; because the breakpoint analysis compares the measures with one another, Fig. 4 and Extended Data Table 3 and Supplementary Table 10 are all fitted on that common sample. The mortality analysis used participants aged 50 years and older, who accounted for 748 of the 822 deaths among participants eligible for mortality linkage, and, unlike the lifespan analyses, retained those top-coded at 80 years; their measure scores were derived on all 8,075 adults aged 20 and over. Of the 4,217 linked participants aged 50 and older, 4,180 carried every wrist-derived score (727 deaths; median follow-up 6.6 years), including 525 aged 80 or older who are not part of the lifespan sample. NHANES protocols were approved by the NCHS Research Ethics Review Board (protocol 2011-17), and all participants gave written informed consent.

### Gait detection and characterization

Both cohorts were processed using the same pipeline, ensuring that each metric had a consistent definition across cohorts. Recordings were retained if they contained at least three valid wear days. Raw triaxial acceleration was resampled to 30 Hz, non-wear was detected from the signal itself, and walking bouts were identified with ElderNet, a self-supervised deep-learning model pre-trained on more than 700,000 person-days of unlabeled wrist accelerometry from UK Biobank^45^ and fine-tuned to detect daily-living walking in older adults^26^. Its gait estimates have also been validated in an external dataset of healthy young adults^27^, and when adults under 40 were excluded, the NHANES breakpoints moved by at most one year for every gait facet with an identifiable breakpoint except gait quantity. Within each detected walking bout, ElderNet was used to derive gait characteristics, including walking speed, cadence, stride length, and regularity^27^. We additionally derived signal-processing-based measures, including arm-swing amplitude, signal-based regularity, signal entropy, and dominant frequency. Further details of the processing pipeline and derived measures are provided in Brand et al. ^27^.

### Gait facets and physical activity

Each of the 70 gait metrics was assigned in advance, before any association with age or outcome was examined, to one of five facets: gait quantity (F1, 7 metrics: daily walking time, daily step count, daily bout counts overall and for bouts exceeding 30 s and 60 s, and the median duration and step count of a bout), gait bout characteristics (F2, 24 metrics: the median and 10th and 90th percentiles of each bout characteristic), within-bout variability (F3, 5 metrics), bout-to-bout variability (F4, 10 metrics) and distribution shape and day-to-day variability (F5, 24 metrics: the Hartigan dip statistic, distribution entropy, Wasserstein distance to a normal distribution, day-to-day distributional stability, and the L-moment skewness and kurtosis of each core bout characteristic). Total daily physical activity was scored on the same recordings by the same procedure, from the median, mean and 10th and 90th percentiles of daily physical activity across recording days; it is derived from the whole signal rather than from detected walking. Analyses were restricted to recordings scorable on every wrist-derived measure reported here, the five gait facets, physical activity and the DLGI (Extended Data Fig. 1).

### Measure scores and the DLGI

Each gait facet and the physical activity measure was reduced to a single summary score by principal component analysis, performed separately within MAP and NHANES. The first principal component was used because it is the weighted combination of a facet’s standardized metrics that captures the most variance they share, giving one score per facet without reference to age or outcomes^46^. In MAP, component loadings were estimated from each participant’s first recording and then applied unchanged to all subsequent recordings. The sign of each gait-facet score was oriented using the MAP in-clinic 8-ft usual-pace gait-speed test, so that higher values consistently represented better gait function. Because this clinical gait test was not available in NHANES, the corresponding NHANES facet scores were sign-aligned to the MAP orientation. Physical activity was oriented using a prespecified canonical metric, again so that higher values indicated better function. Scores were standardized to the first-recording distribution within each cohort; NHANES contributed one recording per participant. The DLGI was then constructed within each cohort as a weighted mean of the five gait-facet scores, with weights given by their loadings on the first principal component of the five facet scores, and re-standardized to its first-recording distribution like each facet score. The DLGI did not incorporate clinical outcomes in its construction. Comparisons of facet structure between cohorts use NHANES restricted to ages 65 and over, matching the MAP age range; analyses of age gradients use the full NHANES adult range, which that restriction would truncate. To test whether the MAP representation transfers unchanged, the MAP loadings were also applied to NHANES participants aged 65 and over. Agreement was assessed in two ways. Tucker’s congruence coefficient compares the loadings directly: it is the cosine of the angle between the two cohorts’ loading vectors for a facet, equals 1 when the metrics contribute to the facet in the same proportions, and is unaffected by the overall scale of the loadings. The second was the correlation, within NHANES, between scores computed with MAP loadings and with NHANES loadings.

### Statistical analysis

#### Covariates

Analyses of wrist-derived measures were adjusted for sex, education and number of valid wear days and, in MAP, for recording season and accelerometer device; NHANES mortality models also included recording season (May to October versus November to April). Survival models additionally included age. Sex was self-reported in both cohorts.

#### Mortality and incident clinical outcomes

All-cause mortality was analyzed using Cox proportional-hazards models with time from the first wrist recording as the time scale. In MAP, participants were followed until death or censored at their last wrist recording or last completed annual clinical evaluation, whichever was later. In NHANES, follow-up extended from the accelerometer examination to death or 31 December 2019.

Incident parkinsonism, mobility disability and cognitive impairment were analyzed in MAP among participants free of the respective outcome at baseline. Onset was assigned at the first annual evaluation meeting outcome criteria when confirmed at the subsequent evaluation or when it was the participant’s final evaluation; analyses using the first qualifying evaluation without confirmation, as in prior MAP studies^47^, were performed as a sensitivity analysis (Supplementary Table 15). Parkinsonism was defined by the presence of at least two of four parkinsonian signs, mobility disability as any difficulty on the Rosow–Breslau scale, and cognitive impairment as a clinical diagnosis of mild cognitive impairment or worse. Death before onset was treated as censoring, yielding cause-specific hazard models.

The proportional-hazards assumption was assessed using Schoenfeld residuals. Where proportionality was rejected, hazard ratios were interpreted as average effects over follow-up, and as a sensitivity analysis each hazard ratio was re-estimated separately within three follow-up periods defined by the tertiles of event times, with equality across periods tested by a likelihood-ratio test (Supplementary Table 16). Discrimination was quantified using Harrell’s concordance index estimated by five-fold cross-validation.

#### Incremental models

For each outcome, four nested Cox models were fitted on identical participants and events, restricted to those with clinic gait speed at baseline: baseline covariates alone, baseline plus clinic gait speed, baseline plus the DLGI, and baseline plus both. Incremental value was assessed by likelihood-ratio testing and change in cross-validated Harrell’s c. In the cross-validation, the facet loadings, score standardization and composite weights were re-estimated within each training fold and applied to the held-out fold, over 20 repeats of five-fold cross-validation; 95% confidence intervals for changes in c came from 500 participant bootstrap replicates that reran the whole pipeline. A separate model sequence entering physical activity, gait quantity and then the remaining gait facets is reported in Supplementary Table 9.

#### Comparison with clinic gait speed and activity measures

Person-specific rates of decline were compared with a bivariate linear mixed-effects model with correlated random intercepts and age slopes for the two standardized measures, adjusted for age, sex and education and, for the wrist measure, recording season, valid wear days and device; visits were paired by annual assessment cycle, and the 95% CI of the slope correlation came from a 2,000-replicate parametric bootstrap. Incremental prognostic value relative to clinic gait speed was tested in both directions with nested Cox models adjusted for age, sex, education, recording season, valid wear days and device (hazard ratio, likelihood-ratio test and change in cross-validated Harrell’s c). For mortality and incident mobility disability, the comparison was repeated with clinic gait speed, total daily physical activity, gait quantity or, as a sensitivity comparator, daily step count as the comparator, and the predicted risk at 5 and 3 years, respectively, was also assessed by the inverse-probability-of-censoring-weighted Brier score and index of prediction accuracy, calibration slope and observed-to-expected ratio, and decision-curve net benefit at a 30% risk threshold. Because death before onset was censored, the predicted 3-year risks of mobility disability were also scored against the Aalen–Johansen cumulative incidence with death as a competing event, using an inverse-probability-of-censoring-weighted Brier score in which deaths before 3 years counted as non-cases; with 11 competing deaths before 3 years, the observed risk changed from 32.1% to 31.8%, and the gain in index of prediction accuracy from adding the DLGI to each comparator decreased by at most 0.004. These cross-validated analyses used 20 repeats of five-fold cross-validation in which the facet principal components, DLGI weights and standardization were re-estimated within each training fold, with 95% CIs from 500 participant bootstrap replicates that reran the entire pipeline. Physical activity was the principal-component score of total daily physical activity, gait quantity the gait quantity facet score from the same fold-internal scorer as the DLGI, and step count the median daily step count, each standardized within the training folds. To test whether this summary discards prognostic information, the DLGI was also replaced by all daily-living gait features in an elastic-net Cox model and a gradient-boosted survival model, with all preprocessing and tuning nested within the training folds (Supplementary Table 8).

#### Within-person change

Longitudinal change in MAP was estimated using linear mixed-effects models with participant-specific random intercepts and slopes, fitted by restricted maximum likelihood. Age was decomposed into between-person mean age and within-person deviation from that mean, with the latter estimating within-person change. Primary models included all participants with valid recordings; models restricted to participants with repeated recordings were fitted as a sensitivity analysis (Supplementary Table 14). Non-linearity was examined in separate models including within- and between-person linear and quadratic age terms (Extended Data Table 1). Individual slopes were the least-squares slope of each participant’s covariate-adjusted score against age, among participants whose recordings spanned at least 6 months; a negative slope was counted as observed decline (Supplementary Table 3). In exploratory analyses, each facet was additionally adjusted for the within- and between-person components of the other four facets (Supplementary Table 4).

#### Super-movers

Participants aged 80 years or older, free of dementia and with in-clinic walking speed at least 1.5 standard deviations above the age- and sex-expected value were classified as super-movers. Differences at the qualifying visit and in subsequent annual change were estimated using linear mixed-effects models adjusted for age, sex and education and, for wrist-derived measures, device, valid wear days and recording season. Because gait bout characteristics are the daily-living analog of the gait-speed criterion used to define super-movers, it was treated as construct validation; gait quantity was prespecified as the primary descriptive comparison. Multiple testing of the remaining wrist-derived measures was controlled separately for baseline differences and rates of change, whereas clinical measures were reported with unadjusted *P* values (Supplementary Table 11).

#### Age-related trajectory breakpoints

In NHANES, age trajectories were estimated using segmented regression with a single breakpoint, selected by grid search over integer ages between the 5th and 95th percentiles of the age distribution. A breakpoint was considered identifiable when its bootstrap 95% confidence interval spanned no more than half the age range and the confidence interval of the slope after it excluded zero. Breakpoint confidence intervals were obtained from 1,000 bootstrap replicates, and pairwise differences between breakpoints from 2,000 paired bootstrap replicates. Analyses used a common complete-case sample, with Holm correction across the 21 pairwise comparisons. Cross-sectional age gradients were compared between NHANES participants aged 65 to 79 years, as NHANES records all ages from 80 upward as 80, and all MAP participants, with NHANES scores fitted on participants aged 65 and over. Each measure’s gradient was the coefficient of age in a linear model with the covariates above, in SD per decade, and the ordering of the five facets was compared by Spearman correlation.

#### NHANES survey design

NHANES analyses incorporated examination weights, divided by two to account for pooling two survey cycles and further adjusted within age, sex and ethnicity strata for accelerometer-data availability. Survival models used survey weights with cluster-robust standard errors at the primary sampling-unit level, whereas uncertainty in segmented-regression analyses was estimated by resampling primary sampling units within strata. Cross-validated Harrell’s *c* and primary cross-sectional age slopes were estimated without survey weights; survey-weighted age slopes were examined in sensitivity analyses. Because public-use NHANES data record all participants aged 80 years or older as age 80, NHANES survival models included an additional indicator for age 80 years or older. Exact age within this group was unavailable.

#### Multiple testing

All statistical tests were two-sided. Pairwise comparisons of breakpoint ages were Holm-corrected. Other prespecified families of related tests were controlled using the Benjamini–Hochberg false-discovery-rate procedure, with correction families defined separately for the corresponding analyses. Analyses were conducted in Python 3.10 using statsmodels, lifelines, scikit-survival and scikit-learn, and the bivariate mixed-effects model in R 4.3.3 using nlme.

## Data availability

Data from the Rush Memory and Aging Project are available to qualified investigators through the Rush Alzheimer’s Disease Center Research Resource Sharing Hub at https://www.radc.rush.edu, subject to a data use agreement. NHANES data, including the raw accelerometry files and the linked mortality file, are publicly available from the National Center for Health Statistics at https://www.cdc.gov/nchs/nhanes.

## Code availability

The code used to process the wrist recordings and reproduce the main analyses is available at https://github.com/yonbrand/daily-living-gait-aging. The trained ElderNet model weights are provided with release v1.0 of the repository. An archived copy will be deposited in Zenodo with a DOI on publication. During peer review, the code is provided to the editor and reviewers as Supplementary Software 1.

## Acknowledgements

The authors sincerely thank the contributors to the RUSH Memory and Aging Project, as well as the dedicated staff at the Rush Alzheimer’s Disease Center for their continuous support. We also thank the participants and staff of the National Health and Nutrition Examination Survey (NHANES) and the National Center for Health Statistics for making these data publicly available.

## Author contributions

Y.E.B. designed the study, developed the gait framework, performed the analyses and wrote the manuscript. S.O. advised on the statistical analyses, contributed to the interpretation of the results and reviewed the manuscript. A.S.B., O.P. and J.M.H. conceptualized, developed and supervised the project.

## Extended Data figures

**Extended Data Figure 1.**
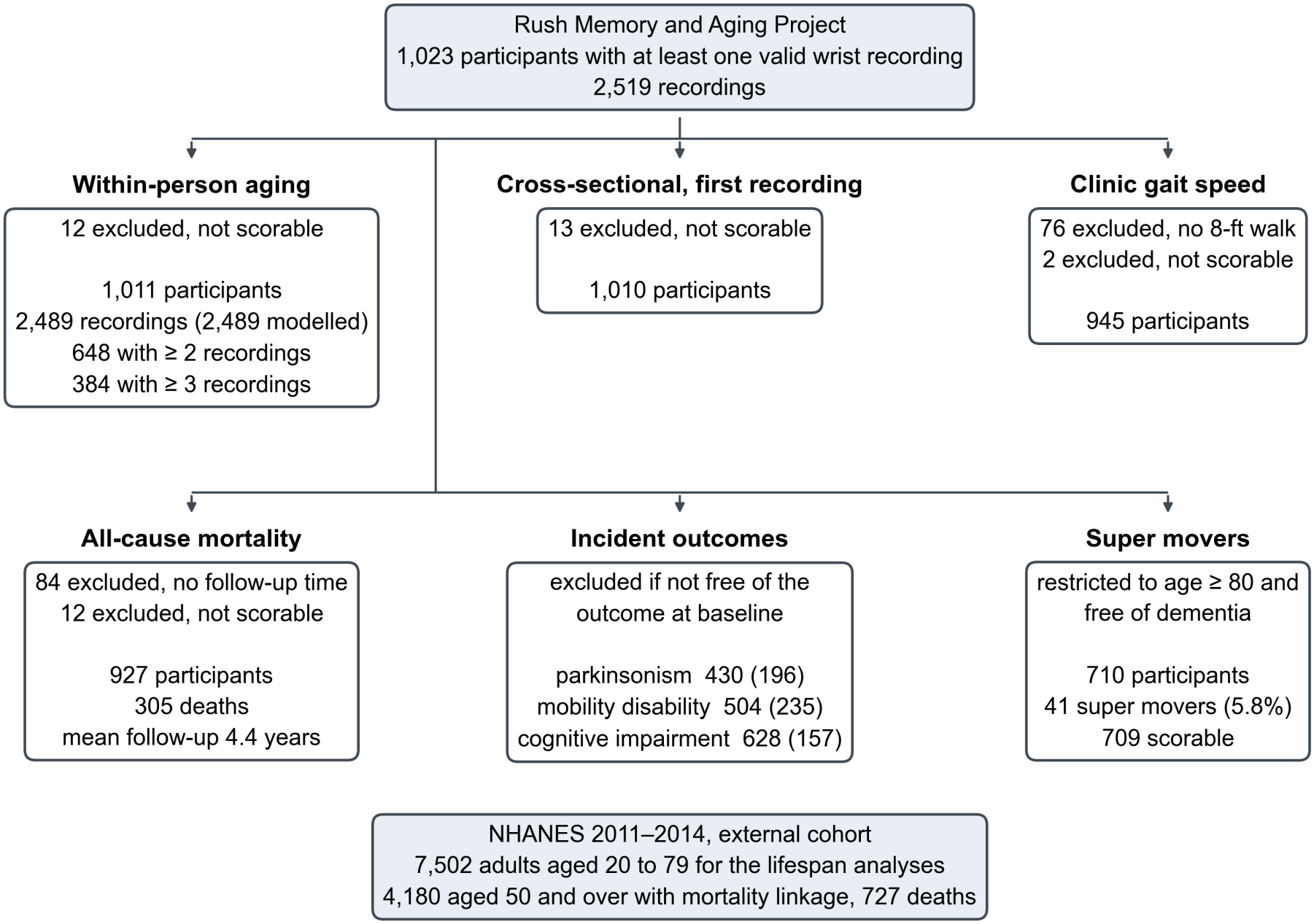
Participants entering each analysis. Every MAP analysis draws on the same Rush Memory and Aging Project cohort of 1,023 participants with at least one valid multiday wrist recording, and each restricts that cohort in the way its design requires. Not scorable means lacking a score on one of the measures reported (the five gait facets, physical activity or the DLGI); every analysis excludes such participants, so that the measures in each table and figure panel are compared on one sample. In the within-person sample the linear rate of change is informed by the participants with two or more recordings and the curvature by those with three or more, while participants recorded once contribute to the intercept, the covariate coefficients and the variance components. The cross-sectional analyses use each participant’s first recording, and the comparison with clinic gait speed the participants who also completed the 8-ft walk at that visit; its outcome models are fitted within the mortality and incident-outcome samples. The mortality analysis excludes participants with no follow-up time after their recording. Each incident-outcome analysis is restricted to participants free of that outcome at the evaluation coinciding with their first recording. The super-mover comparison is restricted by design to participants aged 80 years or older and free of dementia.

**Extended Data Figure 2.**
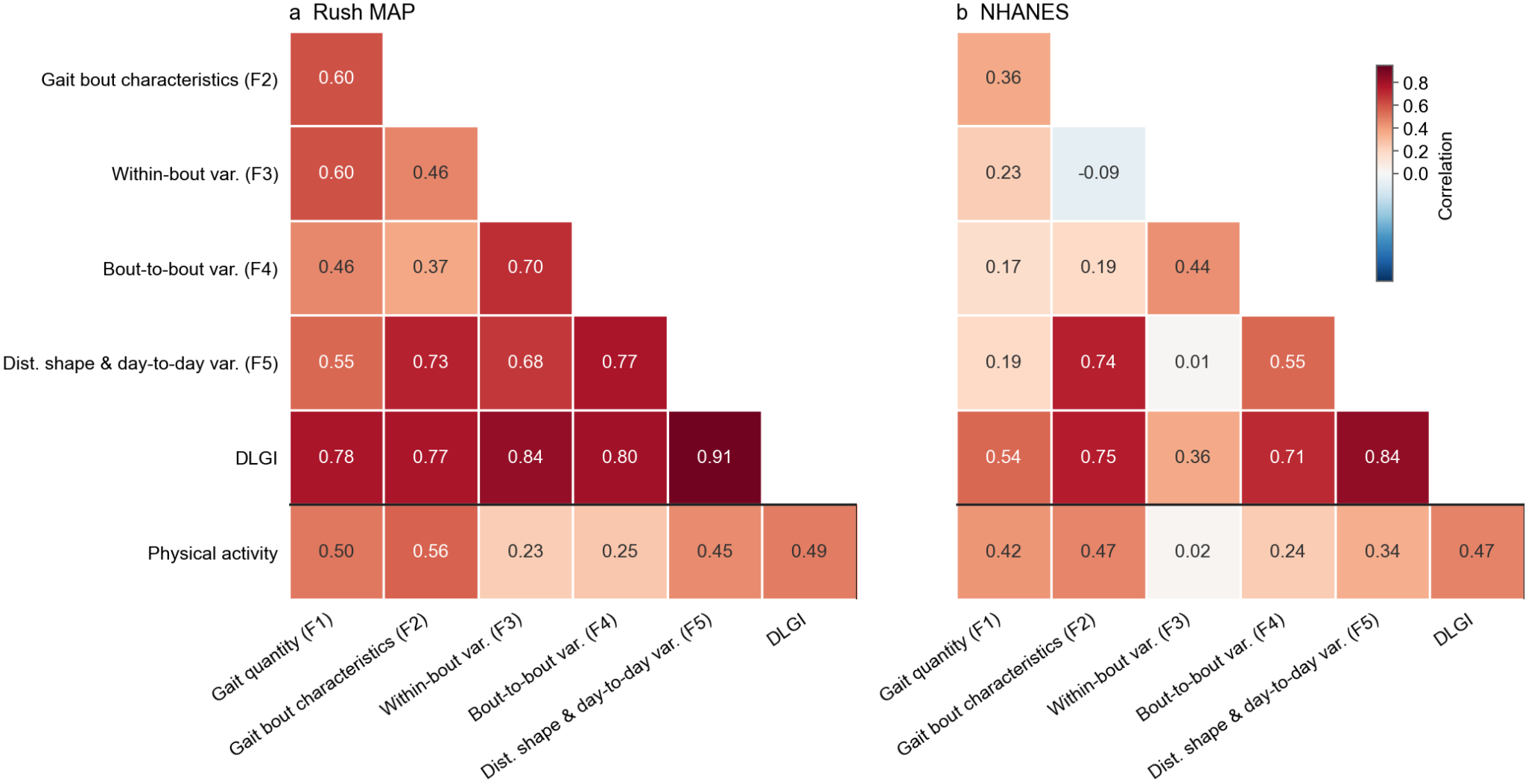
Correlations among the gait facets, the DLGI and physical activity in MAP and NHANES. a, MAP (n = 1,010). b, NHANES 2011-2014, ages 20-79 (n = 7,502). Scores were derived independently within each cohort using the same feature definitions and principal-component procedure, with NHANES facet scores sign-aligned to MAP. The color scale is symmetric about zero, so a negative correlation is blue and a near-zero one is white. Only the lower triangle is drawn; the matrix is symmetric and the diagonal is 1.00 by construction. Averaged over the ten facet pairs, the gait facets were more strongly intercorrelated in MAP (mean r = 0.59; range 0.37 to 0.77) than across the NHANES adult lifespan shown here (mean 0.28; range −0.09 to 0.74), the single negative correlation in either panel being within-bout variability against gait bout characteristics. Restricting NHANES to ages 65 and over, matching the MAP age range, raises the mean to 0.52 with every pair positive (range 0.35 to 0.71). Gait facets correlated with physical activity at a mean of 0.40 in MAP (range 0.23 to 0.56) and 0.30 across the NHANES adult lifespan (range 0.02 to 0.47).

**Extended Data Figure 3.**
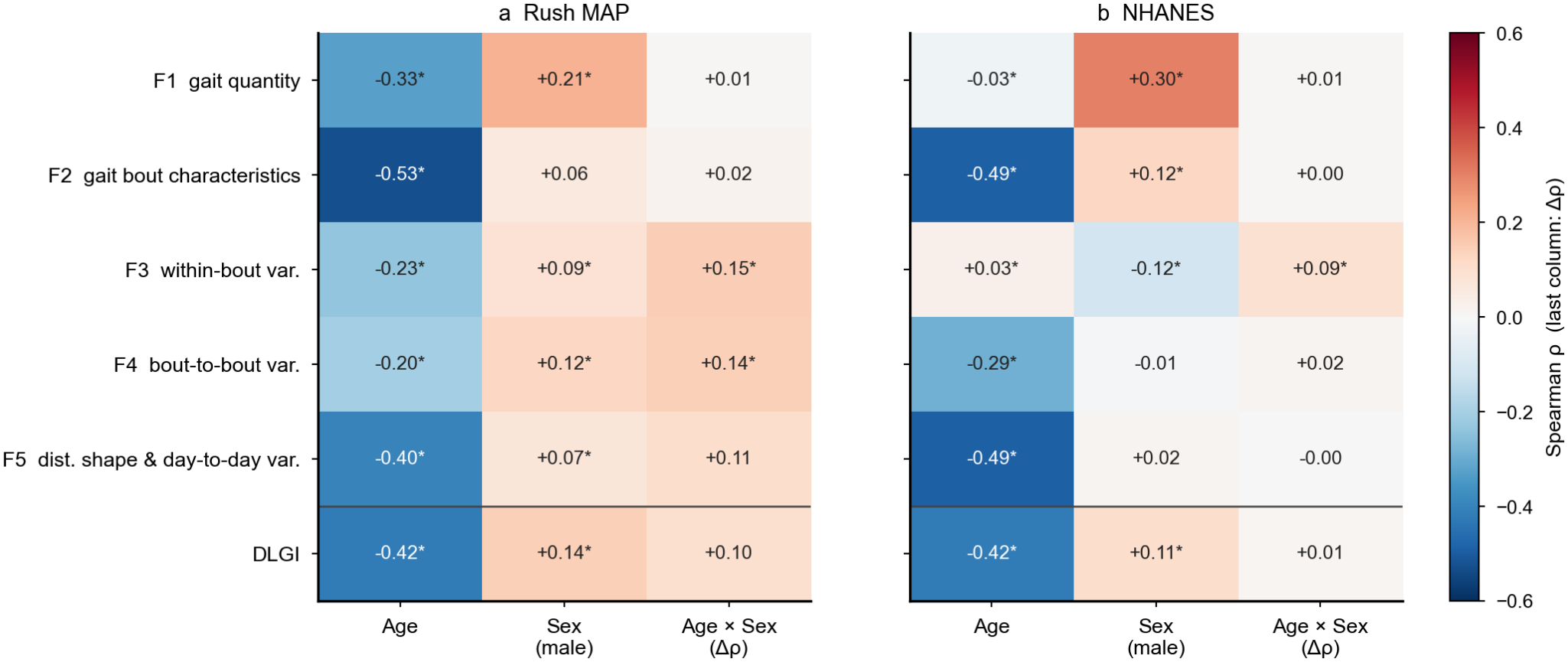
Associations of the gait facets with age and sex in MAP and NHANES. a, MAP, first recording (n = 1,010 scorable on every wrist-derived measure; ages 62–103). b, NHANES 2011–2014 (n = 7,502; ages 20–79). Columns show Spearman correlations with age and sex, and the difference in age correlations between men and women; \**P* < 0.05. For the binary sex variable, the Spearman coefficient is a rank-based measure of the difference between men and women, equivalent to a Mann–Whitney comparison. Positive sex correlations indicate higher scores in men, and positive sex differences indicate a shallower age gradient in men. Age-adjusted sex differences (men minus women, in baseline SD units, from linear regression on sex and age) were, in MAP, 0.50 for gait quantity, 0.18 for gait bout characteristics, 0.25 for within-bout variability, 0.32 for bout-to-bout variability, 0.19 for distribution shape and day-to-day variability, 0.35 for the DLGI and 0.11 for physical activity; in NHANES, 0.60, 0.22, −0.23, 0.01, 0.02, 0.20 and 0.14, respectively.

**Extended Data Figure 4.**
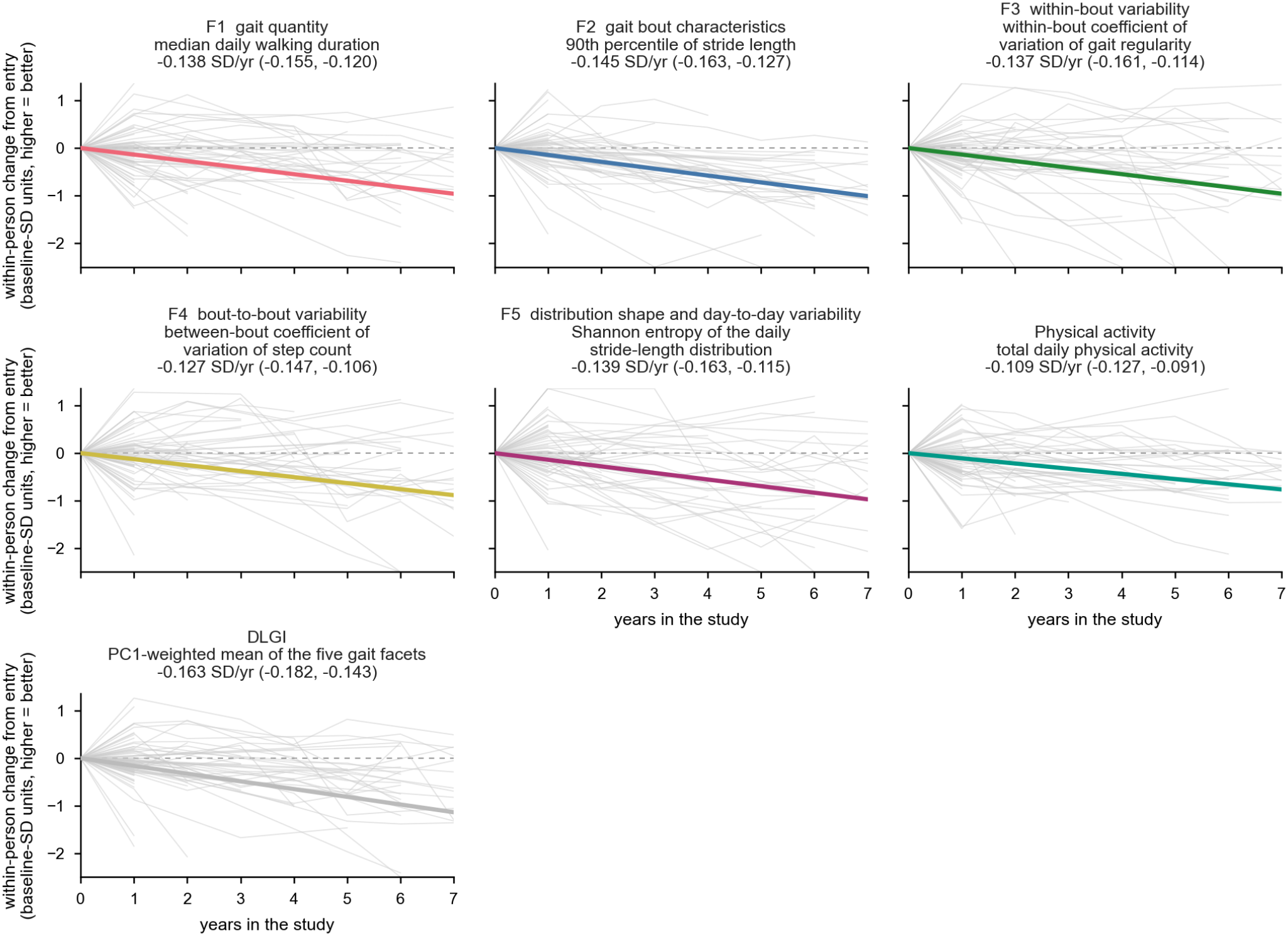
Within-person aging of individual metrics, not composite scores, in MAP. Each of the seven panels stands for one of the five gait facets, physical activity or the DLGI, and plots that measure’s fastest-declining constituent metric rather than its component score, named in the panel title with the annual slope in baseline SD units and its 95% confidence interval. Gray lines show participant trajectories referenced to the first recording; colored lines show the mixed-effects estimate, as in Fig. 2. Raw metrics declined at rates close to their parent composites, so the aging pattern is not an artifact of aggregation.

**Extended Data Figure 5.**
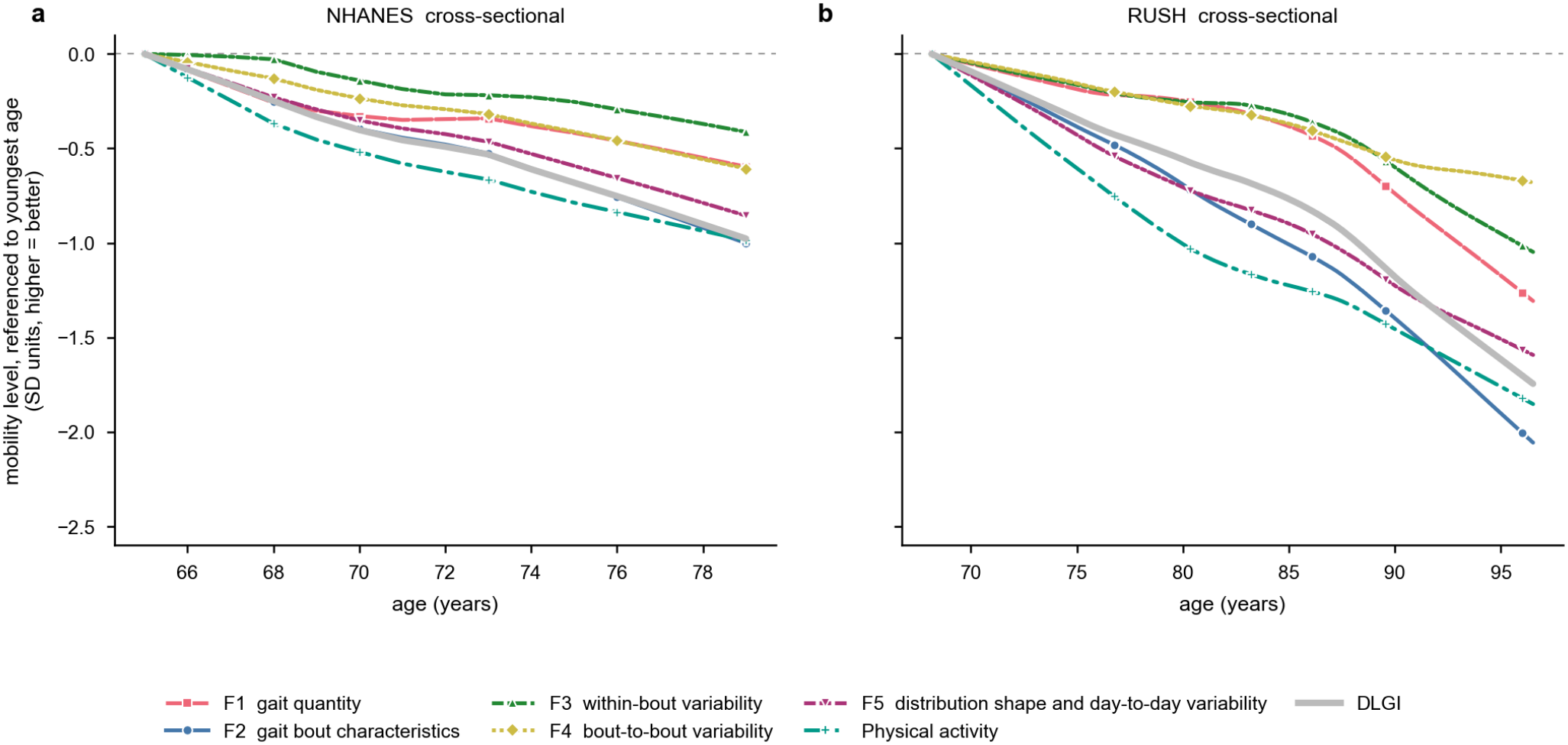
Cross-sectional age gradients of the five gait facets, the DLGI and physical activity in two cohorts. a, NHANES 2011-2014, ages 65 to 79, n = 1,479, ActiGraph, with scores fitted on participants aged 65 and over. b, Rush Memory and Aging Project, first recording per participant, n = 1,010, Axivity or GENEActiv. Each curve is referenced to zero at the youngest age and expressed in SD units, higher indicating better mobility. Every measure is a principal component fit within its own cohort on the same participants and the same SD ruler, so the curves are directly comparable. Curves are adjusted for sex, education and valid wear days, and in MAP additionally for recording season and device.

**Extended Data Figure 6.**
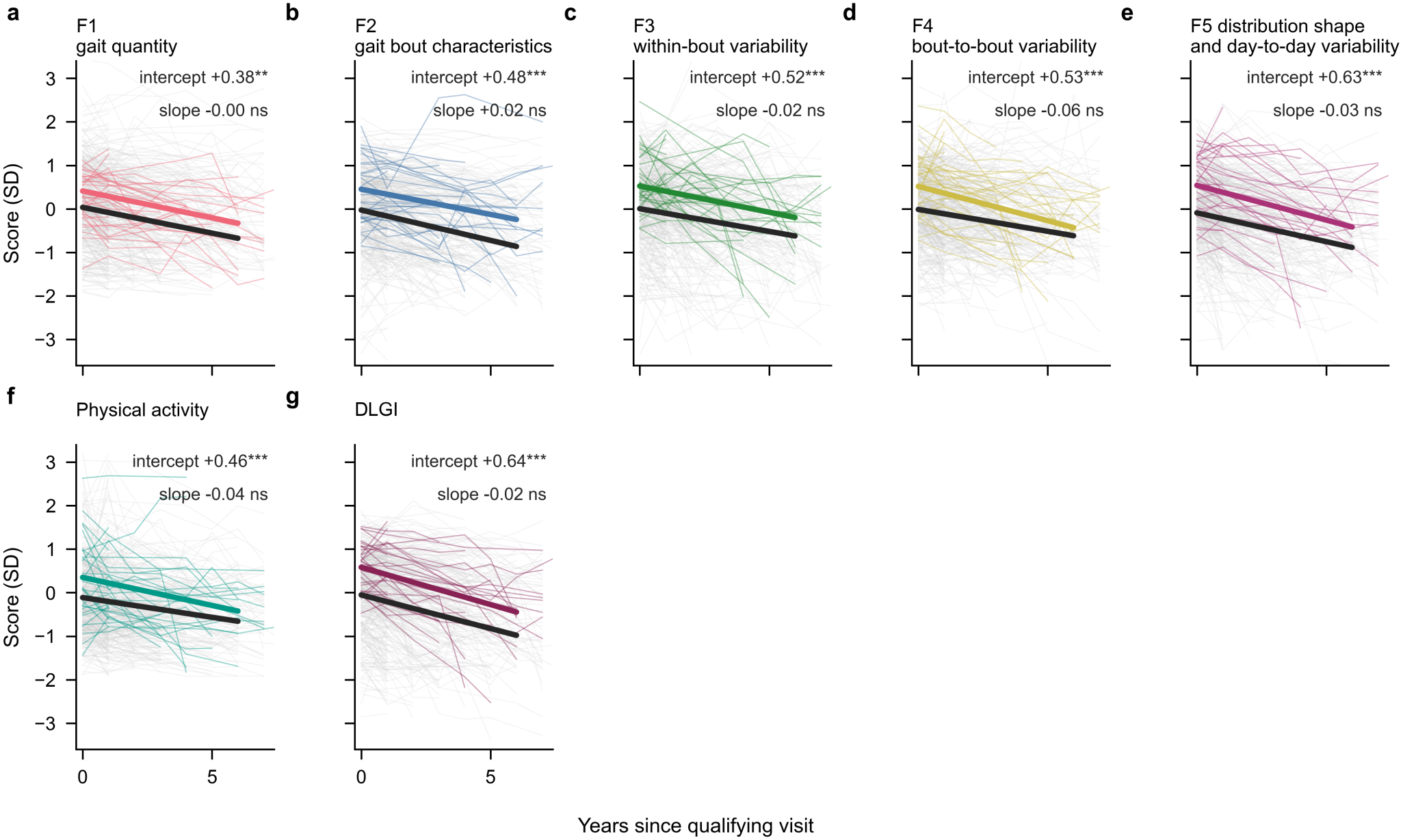
Super-movers show better daily-living gait across all five facets. Participants aged ≥80 years without dementia were classified as super-movers when in-clinic walking speed was ≥1.5 SD above the age- and sex-expected value (41 of 710 participants). a–e, The five gait facets; f, physical activity; g, the DLGI. Gray lines show individual trajectories and thick lines adjusted group means from linear mixed-effects models. Scores are standardized so that higher values indicate better function. Super-movers had higher scores at the qualifying visit on every measure, whereas rates of change did not differ significantly between groups. Models were adjusted for age, sex, education, accelerometer device, valid wear days and recording season. *P < 0.05, **P < 0.01, ***P < 0.001; ns, not significant. Stars mark two-sided P values unadjusted for multiplicity; gait bout characteristics were a prespecified positive control and gait quantity the single prespecified comparison, with Benjamini-Hochberg correction across the remaining five exploratory measures.

## Extended Data tables

**Extended Data Table 1.** Within-person aging of wrist-derived mobility measures in MAP. Annual slopes were estimated using linear mixed-effects models adjusted for sex, education, device, valid wear days and recording season and are expressed in baseline SD units per year. Models included 1,011 participants and 2,489 of the 2,519 recordings, restricted to the visits carrying every wrist-derived score so that every row is estimated on one sample. The change in rate is the quadratic term: a negative value means the decline itself steepens over follow-up. For within-bout variability, the annual decline steepens from about 0.05 SD per year 2.5 years before the midpoint of a participant’s recordings to 0.16 SD per year 2.5 years after it. Curvature is informed only by the 384 participants with three or more recordings, since a curve cannot be fitted to two points. P values are two-sided Wald tests from the mixed-effects models, unadjusted for multiplicity.

| **Facet or measure** | **Within-person slope (baseline SD per year)** | **95% CI** | ***P*** | **N participants** | **N recordings in model** | **N with 2+ recordings** | **Change in rate (SD per year squared)** | **P for change in rate** |
|---|---|---|---|---|---|---|---|---|
| **F1 gait quantity** | −0.133 | −0.152 to −0.115 | <0.001 | 1,011 | 2,489 | 648 | −0.008 (−0.013 to −0.002) | 0.010 |
| **F2 gait bout characteristics** | −0.142 | −0.160 to −0.125 | <0.001 | 1,011 | 2,489 | 648 | −0.005 (−0.010 to 0.000) | 0.06 |
| **F3 within-bout variability** | −0.123 | −0.147 to −0.098 | <0.001 | 1,011 | 2,489 | 648 | −0.011 (−0.018 to −0.003) | 0.005 |
| **F4 bout-to-bout variability** | −0.122 | −0.144 to −0.099 | <0.001 | 1,011 | 2,489 | 648 | 0.000 (−0.007 to 0.007) | 0.94 |
| **F5 distribution shape and day-to-day variability** | −0.142 | −0.161 to −0.122 | <0.001 | 1,011 | 2,489 | 648 | 0.000 (−0.006 to 0.007) | 0.89 |
| **Physical activity** | −0.101 | −0.120 to −0.083 | <0.001 | 1,011 | 2,489 | 648 | −0.005 (−0.011 to 0.001) | 0.13 |
| **DLGI** | −0.163 | −0.182 to −0.144 | <0.001 | 1,011 | 2,489 | 648 | −0.006 (−0.012 to 0.000) | 0.03 |

**Extended Data Table 2.** Incremental predictive performance of the DLGI relative to clinic gait speed, total daily physical activity, gait quantity and, as a sensitivity comparator, daily step count, at 5 years for mortality and 3 years for mobility disability. Twenty repeats of five-fold cross-validation with the facet scores, DLGI weights and standardization re-estimated within each training fold; 95% CIs from 500 participant bootstrap replicates rerunning the whole pipeline. IPA, index of prediction accuracy. Net benefit is at a 30% risk threshold. Across all models, the observed-to-expected ratio ranged from 1.00 to 1.07 and the calibration slope from 0.87 to 0.97. Δc here is Harrell’s c of the predicted 5-year (mortality) or 3-year (mobility disability) risk, whereas Supplementary Table 7 and Fig. 3 use the Cox linear predictor over separate cross-validation draws, so the two estimates can differ slightly (for example, 0.023 and 0.021 for mortality).

| Outcome | Comparison | Δc (95% CI) | ΔIPA (95% CI) | Δ net benefit at 30% (95% CI) |
|---|---|---|---|---|
| **All-cause mortality** | DLGI added to clinic gait speed | 0.023 (0.008 to 0.042) | 0.049 (0.011 to 0.100) | 0.010 (−0.007 to 0.037) |
| **All-cause mortality** | Clinic gait speed added to DLGI | −0.002 (−0.007 to 0.003) | −0.004 (−0.019 to 0.012) | −0.001 (−0.011 to 0.008) |
| **All-cause mortality** | DLGI added to physical activity | 0.030 (0.015 to 0.046) | 0.081 (0.035 to 0.127) | 0.023 (0.002 to 0.042) |
| **All-cause mortality** | Physical activity added to DLGI | 0.000 (−0.006 to 0.004) | −0.004 (−0.020 to 0.008) | −0.004 (−0.016 to 0.005) |
| **All-cause mortality** | DLGI added to gait quantity | 0.013 (0.003 to 0.024) | 0.022 (−0.002 to 0.048) | 0.004 (−0.011 to 0.021) |
| **All-cause mortality** | Gait quantity added to DLGI | 0.000 (−0.005 to 0.003) | 0.002 (−0.008 to 0.019) | 0.003 (−0.005 to 0.014) |
| **All-cause mortality** | DLGI added to daily step count | 0.011 (0.002 to 0.021) | 0.024 (0.002 to 0.047) | 0.010 (−0.006 to 0.022) |
| **All-cause mortality** | Daily step count added to DLGI | 0.000 (−0.005 to 0.005) | 0.002 (−0.007 to 0.015) | 0.003 (−0.006 to 0.014) |
| **Incident mobility disability** | DLGI added to clinic gait speed | 0.027 (0.007 to 0.049) | 0.037 (0.000 to 0.082) | 0.003 (−0.021 to 0.042) |
| **Incident mobility disability** | Clinic gait speed added to DLGI | 0.010 (−0.002 to 0.028) | 0.022 (−0.010 to 0.065) | 0.001 (−0.026 to 0.032) |
| **Incident mobility disability** | DLGI added to physical activity | 0.034 (0.012 to 0.058) | 0.041 (0.005 to 0.087) | 0.015 (−0.013 to 0.045) |
| **Incident mobility disability** | Physical activity added to DLGI | 0.008 (−0.005 to 0.023) | 0.020 (−0.006 to 0.050) | 0.011 (−0.014 to 0.037) |
| **Incident mobility disability** | DLGI added to gait quantity | 0.034 (0.012 to 0.064) | 0.047 (0.007 to 0.095) | 0.011 (−0.019 to 0.051) |
| **Incident mobility disability** | Gait quantity added to DLGI | −0.002 (−0.009 to 0.003) | −0.003 (−0.014 to 0.005) | −0.002 (−0.018 to 0.013) |
| **Incident mobility disability** | DLGI added to daily step count | 0.026 (0.006 to 0.051) | 0.037 (0.003 to 0.082) | 0.009 (−0.020 to 0.041) |
| **Incident mobility disability** | Daily step count added to DLGI | −0.001 (−0.008 to 0.007) | −0.001 (−0.012 to 0.012) | −0.003 (−0.018 to 0.016) |

**Extended Data Table 3.**
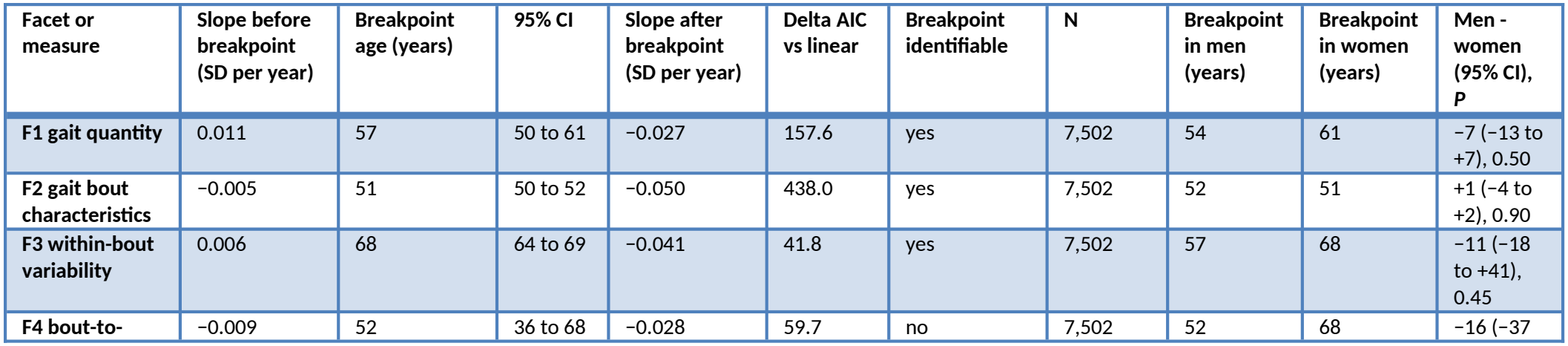
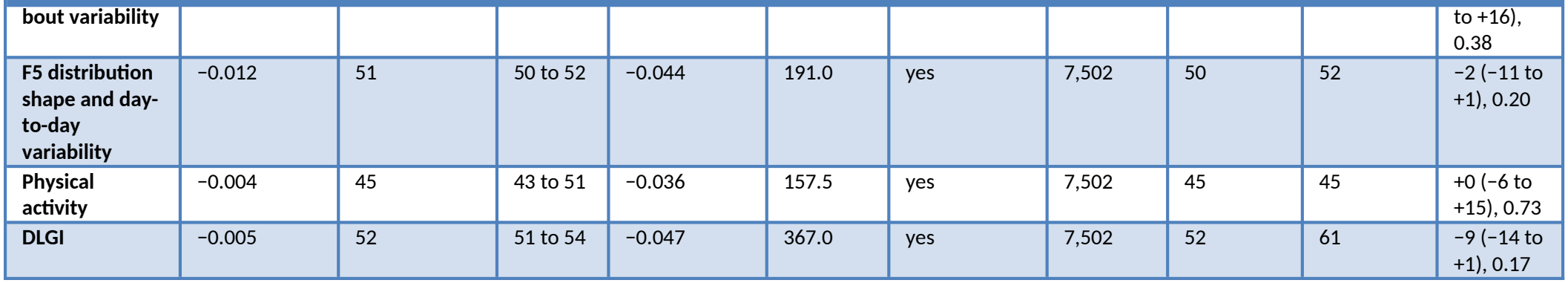
Estimated trajectory breakpoint ages of the five gait facets, the DLGI and physical activity in NHANES. Segmented regression models estimated breakpoint age and slopes before and after the breakpoint for each measure and summary index, adjusted for sex, education and wear days and accounting for the NHANES survey design. Bootstrap 95% confidence intervals are shown for breakpoint estimates. The last three columns give the breakpoint age estimated separately in 3,597 men and 3,905 women and the difference between them, with a bootstrap 95% confidence interval and an uncorrected *P* value. No difference survives Holm correction across the seven measures compared by sex. Scores are standardized and oriented so that higher values indicate better function. With further adjustment for height and body-mass index, breakpoints were 52, 51, 68, 52, 51, 45 and 52 years (in row order; n = 7,459), and with additional adjustment for the number of prescription medications 57, 52, 68, 57, 52, 45 and 54 years (n = 7,457); post-breakpoint slopes changed by at most 0.006 SD per year.

## References

1. Beauchamp, M. K. et al. Establishing global standards on wearable technology for measuring mobility in ageing populations: an international consensus exercise. Age Ageing 55, afaf376 (2026).

2. Bonci, T. et al. An objective methodology for the selection of a device for continuous mobility assessment. Sensors 20, 6509 (2020).

3. Zadka, A. et al. A wearable sensor and machine learning estimate step length in older adults and patients with neurological disorders. npj Digit. Med. 7, 142 (2024).

4. Del Din, S. et al. Measuring gait with an accelerometer-based wearable: influence of device location, testing protocol and age. Physiol. Meas. 37, 1785–1797 (2016).

5. Mirelman, A. et al. Digital mobility measures: a window into real-world severity and progression of parkinson’s disease. Mov. Disord. Off. J. Mov. Disord. Soc. 39, 328–338 (2024).

6. Morris, R. et al. A model of free-living gait: A factor analysis in Parkinson’s disease. Gait Posture 52, 68–71 (2017).

7. Del Din, S. et al. Analysis of free-living gait in older adults with and without Parkinson’s disease and with and without a history of falls: identifying generic and disease-specific characteristics. J. Gerontol. Ser. A 74, 500–506 (2019).

8. Doherty, A. et al. Large scale population assessment of physical activity using wrist worn accelerometers: the UK Biobank study. PLOS ONE 12, e0169649 (2017).

9. Ramakrishnan, R. et al. Accelerometer measured physical activity and the incidence of cardiovascular disease: evidence from the UK Biobank cohort study. PLOS Med. 18, e1003487 (2021).

10. Chudasama, Y. V. et al. Physical activity, multimorbidity, and life expectancy: a UK Biobank longitudinal study. BMC Med. 17, 108 (2019).

11. Hausdorff, J. M. et al. Everyday stepping quantity and quality among older adult fallers with and without mild cognitive impairment: initial evidence for new motor markers of cognitive deficits? J. Gerontol. Ser. A 73, 1078–1082 (2018).

12. Chan, L. L. Y., Choi, T. C. M., Lord, S. R. & Brodie, M. A. Development and large-scale validation of the Watch Walk wrist-worn digital gait biomarkers. Sci. Rep. 12, 16211 (2022).

13. Chan, L. L. Y., Arbona, C. H., Brodie, M. A. & Lord, S. R. Prediction of injurious falls in older adults using digital gait biomarkers extracted from large-scale wrist sensor data. Age Ageing 52, afad179 (2023).

14. Chan, L. L. Y., Espinoza Cerda, M. T., Brodie, M. A., Lord, S. R. & Taylor, M. E. Daily-life walking speed, running duration and bedtime from wrist-worn sensors predict incident dementia: a Watch Walk-UK Biobank study. Int. Psychogeriatr. 37, 100031 (2025).

15. Herrero Pinilla, B., Hong, S., Brodie, M. A., Lord, S. R. & Chan, L. L. Y. More than step counts: Slow walking speed, limited running, and fewer long walks predict cardiovascular mortality in the Walk Watch UK Biobank study. J. Gerontol. Ser. A 80, glaf184 (2025).

16. Yarnall, A. J. et al. The future of clinical trials? Monitoring mobility as an outcome measure in Parkinson’s disease: The mobilise-D study. J. Park. Dis. 16, 110–124 (2026).

17. van Schooten, K. S. et al. Daily-life gait quality as predictor of falls in older people: a 1-year prospective cohort study. PloS One 11, e0158623 (2016).

18. Buchman, A. S. et al. Total daily activity declines more rapidly with increasing age in older adults. Arch. Gerontol. Geriatr. 58, 74–79 (2014).

19. Oveisgharan, S., Wang, T., Hausdorff, J. M., Bennett, D. A. & Buchman, A. S. Motor and nonmotor measures and declining daily physical activity in older adults. JAMA Netw. Open 7, e2432033 (2024).

20. Buchman, A. S. et al. Correlates of person-specific rates of change in sensor-derived physical activity metrics of daily living in the Rush Memory and Aging Project. Sensors 23, 4152 (2023).

21. Koffman, L., Crainiceanu, C. & Muschelli, J. Comparing step counting algorithms for high-resolution wrist accelerometry data in NHANES 2011-2014. Med. Sci. Sports Exerc. 57, 746–755 (2025).

22. Small, S. R. et al. Self-supervised machine learning to characterize step counts from wrist-worn accelerometers in the UK Biobank. Med. Sci. Sports Exerc. 56, 1945–1953 (2024).

23. Matabuena, M., Félix, P., Hammouri, Z. A. A., Mota, J. & del Pozo Cruz, B. Physical activity phenotypes and mortality in older adults: a novel distributional data analysis of accelerometry in the NHANES. Aging Clin. Exp. Res. 34, 3107–3114 (2022).

24. Wanigatunga, A. A. et al. Association of total daily physical activity and fragmented physical activity with mortality in older adults. *JAMA Netw*. Open 2, e1912352 (2019).

25. Wanigatunga, A. A. et al. Wrist-worn accelerometry, aging, and gait speed in the Baltimore Longitudinal Study of Aging. J. Aging Phys. Act. 31, 408–416 (2023).

26. Brand, Y. E. et al. Self-supervised learning of wrist-worn daily living accelerometer data improves the automated detection of gait in older adults. Sci. Rep. 14, 20854 (2024).

27. Brand, Y. E. et al. Continuous assessment of daily-living gait using self-supervised learning of wrist-worn accelerometer data. *npj Digit*. Med. 9, 338 (2026).

28. Johnson, C. L., Dohrmann, S. M., Burt, V. L. & Mohadjer, L. K. National Health and Nutrition Examination Survey: sample design, 2011–2014. Vital Health Stat. Ser. 2 162, 1–33 (2014).

29. Verghese, J. et al. Super movers: epidemiology and biology of a novel exceptional aging phenotype. J. Gerontol. Ser. A 80, glaf107 (2025).

30. Verghese, J., Wang, C., Lipton, R. B., Holtzer, R. & Xue, X. Quantitative gait dysfunction and risk of cognitive decline and dementia. J. Neurol. Neurosurg. Psychiatry 78, 929–935 (2007).

31. Hollman, J. H., McDade, E. M. & Petersen, R. C. Normative spatiotemporal gait parameters in older adults. Gait Posture 34, 111–118 (2011).

32. Lord, S. et al. Independent domains of gait in older adults and associated motor and nonmotor attributes: validation of a factor analysis approach. J. Gerontol. Ser. A 68, 820–827 (2013).

33. Albites-Sanabria, J. et al. Walking into aging: real-world mobility patterns and digital benchmarks from the InCHIANTI Study. npj Aging 11, 60 (2025).

34. Koch, S. et al. Aggregation framework for continuous digital health measures and application to walking activity data. npj Digit. Med. 10.1038/s41746-026-03222-z (2026).

35. Chan, L. L. Y., Lord, S. R. & Brodie, M. A. Daily-life walking speed, quality and quantity derived from a wrist motion sensor: large-scale normative data for middle-aged and older adults. Sensors 24, 5159 (2024).

36. Studenski, S. et al. Gait speed and survival in older adults. JAMA 305, 50–58 (2011).

37. Hillel, I. et al. Is every-day walking in older adults more analogous to dual-task walking or to usual walking? Elucidating the gaps between gait performance in the lab and during 24/7 monitoring. Eur. Rev. Aging Phys. Act. 16, 6 (2019).

38. Czech, M. D. et al. Age and environment-related differences in gait in healthy adults using wearables. Npj Digit. Med. 3, 127 (2020).

39. Haddadj, R. et al. Clinical Walking Speed, Free-Living Walking Cadence, and All-Cause Mortality. JAMA Netw. Open 9, e2640122 (2026).

40. Rasmussen, L. J. H. et al. Association of Neurocognitive and Physical Function With Gait Speed in Midlife. *JAMA Netw*. Open 2, e1913123 (2019).

41. von Elm, E. et al. The Strengthening the Reporting of Observational Studies in Epidemiology (STROBE) statement: guidelines for reporting observational studies. Lancet 370, 1453–1457 (2007).

42. Collins, G. S. et al. TRIPOD+AI statement: updated guidance for reporting clinical prediction models that use regression or machine learning methods. BMJ 385, e078378 (2024).

43. Bennett, D. A. et al. Religious Orders Study and Rush Memory and Aging Project. J. Alzheimers Dis. 64, S161–S189 (2018).

44. Bennett, D. A. et al. Overview and findings from the Rush Memory and Aging Project. Curr. Alzheimer Res. 9, 646–663 (2012).

45. Yuan, H. et al. Self-supervised learning for human activity recognition using 700,000 person-days of wearable data. *npj Digit*. Med. 7, 91 (2024).

46. Jolliffe, I. T. & Cadima, J. Principal component analysis: a review and recent developments. Philos. Trans. R. Soc. A 374, 20150202 (2016).

47. Oveisgharan, S., Yu, L., Bennett, D. A. & Buchman, A. S. Incident mobility disability, parkinsonism, and mortality in community-dwelling older adults. PLOS ONE 16, e0246206 (2021).

