## Supplementary Information for "Multifaceted Daily-Living Gait Reveals Age-Related Differences during Midlife and Predicts Adverse Health Outcomes"

### Supplementary figures

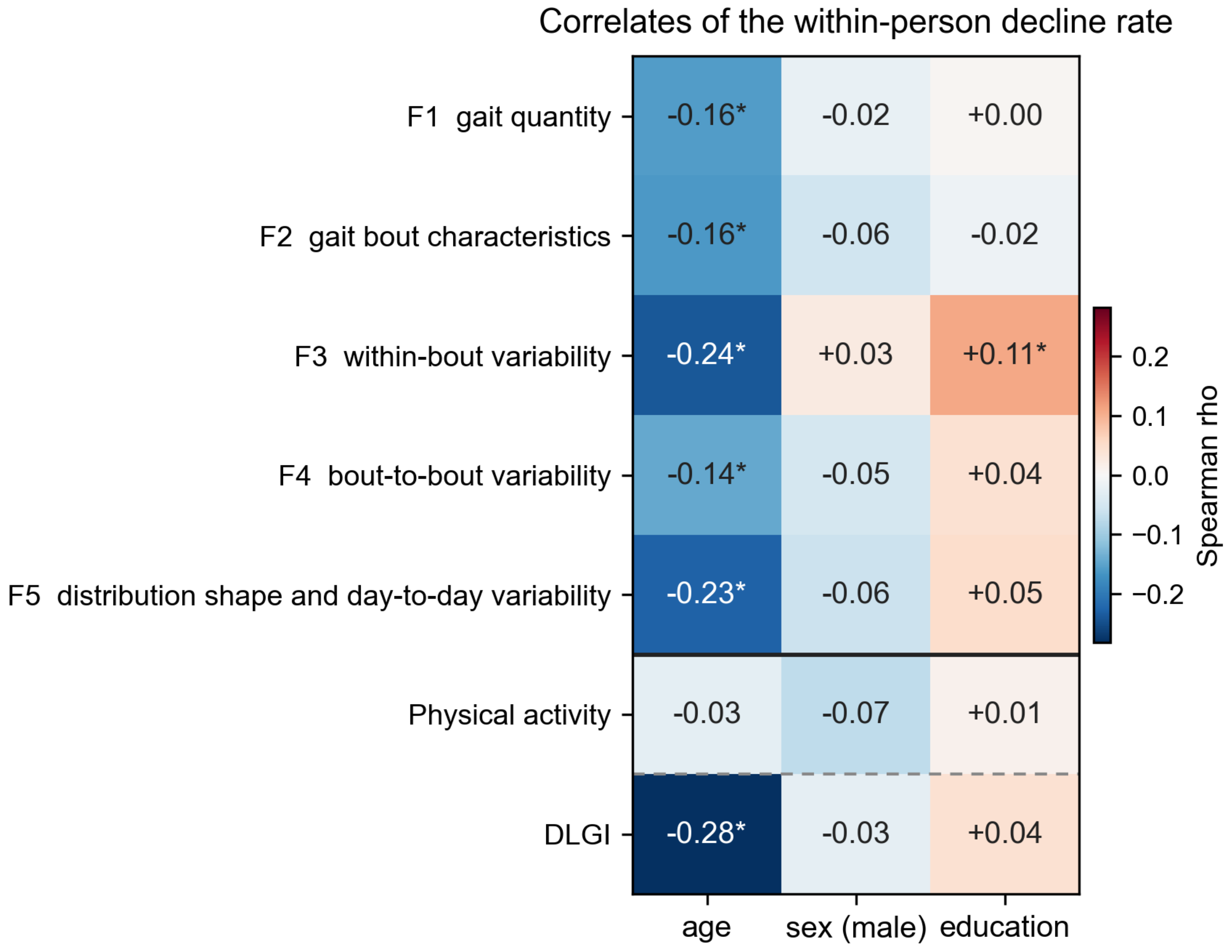


**Supplementary Figure 1. Correlates of the within-person rate of change.** Spearman correlations between each participant's rate of change on a measure and their age at the first recording, sex and years of education, in the 648 MAP participants with two or more recordings at least six months apart, all scorable on every wrist-derived measure. Rates of change were estimated per participant by ordinary least squares on scores first adjusted for sex, education, valid wear days and accelerometer device, and are expressed in baseline SD per year. Scores are oriented so that higher values indicate better function, so a negative correlation with age means participants who were older at their first recording declined faster, and a negative correlation with sex means men declined faster. The solid line separates the five gait facets from physical activity and the dashed line separates both from the DLGI. * denotes $P < 0.05$, uncorrected.

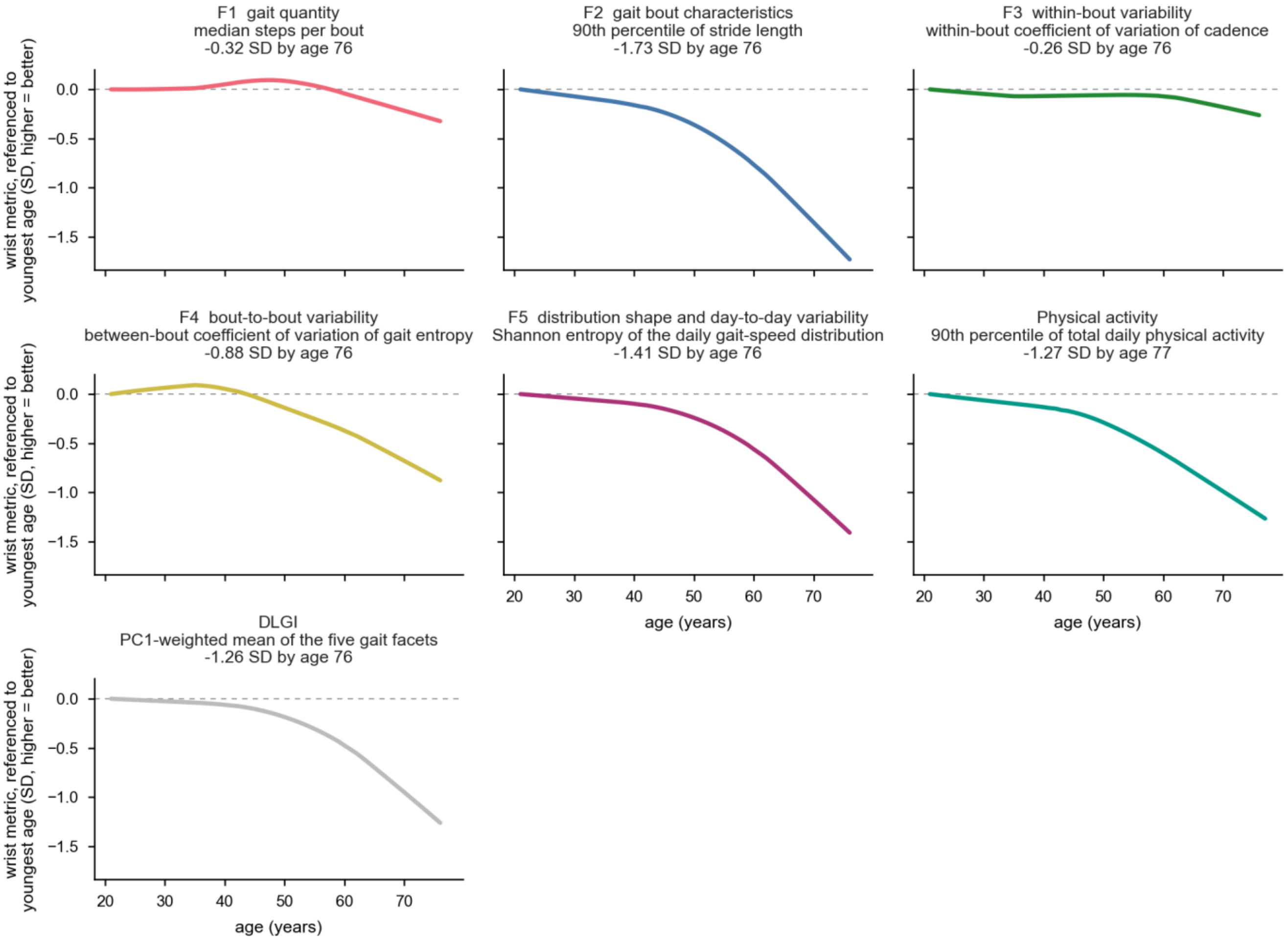


**Supplementary Figure 2. Cross-sectional age trajectories of representative wrist metrics in NHANES (ages 20 to 79).** The seven panels match Extended Data Fig. 4, each represented by the metric that ages fastest within NHANES itself, named in the panel title with the net change in SD units by the oldest age. Metrics are expressed in SD units, oriented so that higher indicates better function and referenced to the youngest age, and are adjusted for sex, education and wear days. Because each cohort selects its own steepest member, a measure can be represented by one metric here and a different one in Extended Data Fig. 4. Gait bout characteristics fell earliest and most steeply, gait quantity rose until about age 50 before declining, and within-bout variability changed least across the adult lifespan.

### Supplementary tables

**Supplementary Table 1. Features comprising the five gait facets and physical activity. The 74 accelerometry features included 70 gait metrics assigned a priori to five facets of mobility organization and 4 features describing total daily physical activity.** Rows group related features and report the number of derived variables and their definitions. Each measure was summarized by principal component analysis, with scores oriented so that higher values indicate better function.

| Facet | Measure name | Feature group | n features | Definition |
| --- | --- | --- | --- | --- |
| **F1** | Gait quantity | Daily walking time | 1 | Minutes per day spent in detected walking bouts, median across recording days |
| **F1** | Gait quantity | Daily step count | 1 | Steps per day summed over detected bouts, median across recording days |
| **F1** | Gait quantity | Walking bouts per day | 3 | Number of walking bouts per day at three duration thresholds (any bout, longer than 30 s, longer than 60 s), median across recording days; the thresholds separate sustained walking from brief transfers |
| **F1** | Gait quantity | Bout duration | 1 | Duration of a walking bout in seconds, median across bouts |
| **F1** | Gait quantity | Steps per bout | 1 | Steps taken in a walking bout, median across bouts |
| **F2** | Gait bout characteristics | Gait speed | 3 | Walking speed in m/s, predicted by ElderNet for each 10 s window of a bout. Summarized over all walking bouts of the recording as the median and the 10th and 90th percentiles, so each metric contributes its typical, low and high end. |
| **F2** | Gait bout characteristics | Cadence | 3 | Steps per minute, predicted per 10 s window by the same model. Summarized over all walking bouts of the recording as the median and the 10th and 90th percentiles. |
| **F2** | Gait bout characteristics | Stride length | 3 | Stride length in m, derived as 120 x speed / cadence rather than predicted directly. Summarized over all walking bouts of the recording as the median and the 10th and 90th percentiles. |
| **F2** | Gait bout characteristics | Arm-swing amplitude | 3 | Amplitude of the wrist acceleration swing in g: median positive minus median negative acceleration peak, peaks separated by at least 0.75 of a step period (Brink-Kjær, A. et al. Preprint at medRxiv https://doi.org/10.1101/2023.08.01.23293509 (2023)). Summarized over all walking bouts of the recording as the median and the 10th and 90th percentiles. |
| **F2** | Gait bout characteristics | Gait regularity (deep learning) | 3 | Consistency of the acceleration signal, predicted per 10 s window by the ElderNet regularity model; unitless, higher is more regular. Summarized over all walking bouts of the recording as the median and the 10th and 90th percentiles. |
| **F2** | Gait bout characteristics | Gait regularity (autocorrelation) | 3 | Consistency from the autocorrelation of the acceleration magnitude over the whole bout, by signal processing rather than a model; unitless. Summarized over all walking bouts of the recording as the median and the 10th and 90th percentiles. |
| **F2** | Gait bout characteristics | Signal entropy | 3 | Sample entropy ($m = 2$, $r = 0.15$) of the bout acceleration magnitude; higher means a less predictable, less repetitive signal. Summarized over all walking bouts of the recording as the median and the 10th and 90th percentiles. |
| **F2** | Gait bout characteristics | Dominant stepping frequency | 3 | Frequency in Hz of the largest peak of the bout power spectral density within the gait band. Summarized over all walking bouts of the recording as the median and the 10th and 90th percentiles. |
| **F3** | Within-bout variability | Within-bout coefficient of variation | 5 | How much a metric fluctuates inside a single walk: the standard deviation across the 10 s windows of a bout, taken as the median over bouts and divided by that person's median value of the metric, which makes it scale-free and so comparable with the bout-to-bout variability of F4. Computed for gait speed, cadence, stride length and gait regularity (deep learning), and arm-swing amplitude |
| **F4** | Bout-to-bout variability | Bout-to-bout coefficient of variation | 10 | How much walking differs from one walk to the next: the standard deviation across all bouts of the recording divided by their mean. Computed for the eight bout metrics of F2 plus bout duration and steps per bout |

| Facet | Measure name | Feature group | n features | Definition |
| --- | --- | --- | --- | --- |
| **F5** | Distribution shape and day-to-day variability | Multimodality (Hartigan dip statistic) | 4 | Departure of the bout distribution from a single mode; a high value means walking splits into separate slow and fast modes rather than varying around one typical value. Computed for each of the four core metrics (gait speed, cadence, stride length and gait regularity (deep learning)) |
| **F5** | Distribution shape and day-to-day variability | Distribution entropy | 4 | Shannon entropy of the bout distribution; how evenly the person spreads across their own range rather than concentrating in part of it. Computed for each of the four core metrics (gait speed, cadence, stride length and gait regularity (deep learning)) |
| **F5** | Distribution shape and day-to-day variability | Distance from a Gaussian | 4 | Wasserstein distance between the bout distribution and a normal distribution of the same mean and standard deviation. Computed for each of the four core metrics (gait speed, cadence, stride length and gait regularity (deep learning)) |
| **F5** | Distribution shape and day-to-day variability | Day-to-day distribution stability | 4 | Mean Wasserstein distance between the distributions of each pair of recording days; a high value means the whole distribution, not just its average, shifts from one day to the next. Computed for each of the four core metrics (gait speed, cadence, stride length and gait regularity (deep learning)) |
| **F5** | Distribution shape and day-to-day variability | L-skewness | 4 | Asymmetry of the bout distribution, as an L-moment rather than the ordinary third moment so that a few unusual bouts cannot dominate it. Computed for each of the four core metrics (gait speed, cadence, stride length and gait regularity (deep learning)) |
| **F5** | Distribution shape and day-to-day variability | L-kurtosis | 4 | Tailedness of the bout distribution, as an L-moment; high values mean the extremes sit far from the bulk of the walking. Computed for each of the four core metrics (gait speed, cadence, stride length and gait regularity (deep learning)) |
| **PA** | Physical activity | Total daily physical activity | 4 | Sum over a day of the 15 s epoch sums of Euclidean Norm Minus One (ENMO) in g, i.e. the total quantity of wrist movement whether or not it is walking, summarized across recording days by four facet statistics (median, mean, 10th and 90th percentiles). |

**Supplementary Table 2. Proportion of variance captured by the first principal component within each facet and physical activity, in both cohorts, and transfer of the MAP loadings to NHANES.** Values are the share of variance the first principal component explains among the metrics assigned to that facet, computed independently within each cohort using the same feature definitions. For the DLGI the value is the share of variance among the five facet scores taken by their first principal component, whose loadings set the DLGI weights, and its congruence compares those five weights. The NHANES lifespan column includes all adults aged 20 and over, including those top-coded at 80. The NHANES column headed 65+ restricts that cohort to the age range MAP covers, so the two are compared at comparable ages; the difference and its 95% confidence interval are MAP minus NHANES 65+, from 1,000 bootstrap resamples of participants. The overlap is partial: NHANES top-codes age at 80 while MAP has a mean age of 83 and extends to 103. Differences are at most 0.03 for the five gait facets; the facet scores were somewhat more closely correlated with one another in MAP, so their first component took a larger share there (0.68 against 0.62). Physical activity is the exception, cohering more tightly in NHANES (0.96 against 0.86); it is the only measure derived from the whole accelerometer signal rather than from detected walking, and it carries just four features, so it is the most sensitive to how each study's device summarizes activity. The last two columns test whether the MAP representation transfers unchanged to NHANES participants aged 65 and over: Tucker's congruence coefficient between the MAP and NHANES loadings, and the correlation between scores computed with MAP loadings and with NHANES loadings.

| Facet or measure | MAP | NHANES (20+) | NHANES (65+) | MAP - NHANES (65+) | 95% CI | Loading congruence, MAP vs NHANES (65+) | Score correlation, MAP vs NHANES loadings (65+) |
| --- | --- | --- | --- | --- | --- | --- | --- |
| **Gait quantity** | 0.80 | 0.75 | 0.79 | 0.01 | 0.00 to 0.03 | 1.00 | 1.00 |
| **Gait bout characteristics** | 0.51 | 0.52 | 0.50 | 0.01 | −0.01 to 0.03 | 0.99 | 1.00 |
| **Within-bout variability** | 0.62 | 0.63 | 0.62 | 0.01 | −0.01 to 0.03 | 0.99 | 1.00 |
| **Bout-to-bout variability** | 0.37 | 0.43 | 0.40 | −0.03 | −0.06 to 0.00 | 0.99 | 1.00 |
| **Distribution shape and day-to-day variability** | 0.25 | 0.36 | 0.26 | −0.02 | −0.03 to −0.01 | 0.89 | 0.95 |
| **DLGI** | 0.68 | 0.48 | 0.62 | 0.06 | 0.04 to 0.09 | 1.00 | 0.99 |
| **Physical activity** | 0.86 | 0.93 | 0.96 | −0.10 | −0.21 to −0.01 | 1.00 | 1.00 |

**Supplementary Table 3. Participants with a negative individual slope.** Individual slopes are the least-squares slope of each participant's score against age, after adjustment for sex, education, valid wear days and accelerometer device, among participants whose recordings spanned at least 6 months. A negative slope is counted as observed decline, not as statistically established decline in that participant. Mixed-model slopes are the person-specific slopes (fixed plus random within-person age slope) from the random-slope models of Fig. 2, which shrink towards the group mean. Physical activity is shown as a comparator. Values are percentages of participants.

| Measure | Individual slope, 2+ recordings (n = 648) | Individual slope, 3+ recordings (n = 384) | Mixed-model slope, 2+ recordings (n = 648) |
| --- | --- | --- | --- |
| **F1 gait quantity** | 72.7 | 81.0 | 99.2 |
| **F2 gait bout characteristics** | 78.9 | 86.2 | 99.4 |
| **F3 within-bout variability** | 67.6 | 72.1 | 90.4 |
| **F4 bout-to-bout variability** | 67.7 | 74.5 | 94.4 |
| **F5 distribution shape and day-to-day variability** | 73.8 | 81.8 | 98.8 |
| **DLGI** | 78.4 | 84.9 | 98.5 |
| **Physical activity** | 68.8 | 75.8 | 99.7 |
| **Negative on all five facets** | 35.6 | 46.4 | – |
| **Negative on at least four facets** | 58.6 | 69.5 | – |
| **Negative on at least three facets** | 77.5 | 86.2 | – |
| **Negative on no facet** | 2.0 | 1.0 | – |

**Supplementary Table 4. Exploratory mutually adjusted within-person age slopes of the five gait facets.** Each facet's within-person age slope was re-estimated after adjustment for the within- and between-person components of the other four facet scores. Attenuation indicates the percentage reduction in the unadjusted slope, and a value above 100% indicates that the adjusted slope changed sign; adjusted slopes are expressed in baseline SD units per year. DLGI weights are first principal component (PC1) loadings of the five facet scores. Because the facets are correlated time-varying measures that may change jointly with aging, these estimates describe shared versus residual longitudinal variation and are not interpreted as independent effects of aging. 95% confidence intervals and *P* values are from the same mutually adjusted models.

| Facet | Attenuation under mutual adjustment (%) | Adjusted slope (SD per year) | 95% CI | *P* | Weight in the DLGI (PC1 loading) |
|---|---|---|---|---|---|
| **F1 gait quantity** | 66.3 | −0.044 | −0.059 to −0.030 | <0.001 | 0.19 |
| **F2 gait bout characteristics** | 53.1 | −0.067 | −0.080 to −0.053 | <0.001 | 0.19 |
| **F3 within-bout variability** | 110.6 | +0.013 | −0.006 to +0.031 | 0.18 | 0.21 |
| **F4 bout-to-bout variability** | 82.3 | −0.021 | −0.035 to −0.008 | 0.002 | 0.19 |
| **F5 distribution shape and day-to-day variability** | 88.7 | −0.016 | −0.028 to −0.004 | 0.008 | 0.22 |

**Supplementary Table 5. Cross-validated discrimination of mobility models for mortality and incident outcomes.** Each row reports Harrell’s c for the covariate model and after adding the indicated mobility measure, together with the cross-validated increment and bootstrap 95% CI. Models used the same adjustment set within each comparison. Significance of the increment was assessed with BH-FDR correction within each figure-specific set. Schoenfeld-test *P* values are reported for the mobility term where available.

| Outcome | Cohort | Measure | n | Events | c, covariates only | c, with measure | Change in c (95% CI) | q < 0.05 | Schoenfeld P |
|---|---|---|---|---|---|---|---|---|---|
| **All-cause mortality** | MAP | F1 gait quantity | 927 | 305 | 0.74 | 0.77 | +0.027 (+0.013 to +0.042) | yes | <0.001 |
| **All-cause mortality** | MAP | F2 gait bout characteristics | 927 | 305 | 0.74 | 0.77 | +0.030 (+0.015 to +0.045) | yes | <0.001 |
| **All-cause mortality** | MAP | F3 within-bout variability | 927 | 305 | 0.74 | 0.76 | +0.023 (+0.012 to +0.036) | yes | <0.001 |
| **All-cause mortality** | MAP | F4 bout-to-bout variability | 927 | 305 | 0.74 | 0.76 | +0.021 (+0.009 to +0.035) | yes | <0.001 |
| **All-cause mortality** | MAP | F5 distribution shape and day-to-day variability | 927 | 305 | 0.74 | 0.78 | +0.035 (+0.020 to +0.052) | yes | 0.005 |
| **All-cause mortality** | MAP | DLGI | 927 | 305 | 0.74 | 0.78 | +0.040 (+0.024 to +0.057) | yes | <0.001 |
| **All-cause mortality** | MAP | Physical activity | 927 | 305 | 0.74 | 0.75 | +0.009 (−0.001 to +0.020) | no | 0.009 |
| **All-cause mortality** | MAP | All gait facets (joint) | 927 | 305 | 0.74 | 0.78 | +0.041 (+0.024 to +0.059) | yes | |
| **All-cause mortality** | NHANES 2011-2014 | F1 gait quantity | 4,180 | 727 | 0.75 | 0.78 | +0.028 (+0.017 to +0.039) | yes | 0.002 |
| **All-cause mortality** | NHANES 2011-2014 | F2 gait bout characteristics | 4,180 | 727 | 0.75 | 0.80 | +0.040 (+0.029 to +0.052) | yes | 0.175 |
| **All-cause mortality** | NHANES 2011-2014 | F3 within-bout variability | 4,180 | 727 | 0.75 | 0.77 | +0.017 (+0.009 to +0.024) | yes | 0.032 |
| **All-cause mortality** | NHANES 2011-2014 | F4 bout-to-bout variability | 4,180 | 727 | 0.75 | 0.77 | +0.013 (+0.005 to +0.021) | yes | 0.388 |
| **All-cause mortality** | NHANES 2011-2014 | F5 distribution shape and day-to-day variability | 4,180 | 727 | 0.75 | 0.77 | +0.011 (+0.004 to +0.018) | yes | 0.549 |
| **All-cause mortality** | NHANES 2011-2014 | DLGI | 4,180 | 727 | 0.75 | 0.79 | +0.036 (+0.024 to +0.048) | yes | 0.070 |
| **All-cause mortality** | NHANES 2011-2014 | Physical activity | 4,180 | 727 | 0.75 | 0.79 | +0.034 (+0.022 to +0.044) | yes | 0.021 |
| **All-cause mortality** | NHANES 2011-2014 | All gait facets (joint) | 4,180 | 727 | 0.75 | 0.80 | +0.049 (+0.037 to +0.060) | yes | |
| **Incident parkinsonism** | MAP | F1 gait quantity | 430 | 196 | 0.77 | 0.77 | +0.002 (−0.003 to +0.007) | no | 0.553 |
| **Incident parkinsonism** | MAP | F2 gait bout characteristics | 430 | 196 | 0.77 | 0.79 | +0.020 (+0.001 to +0.041) | no | 0.956 |
| **Incident parkinsonism** | MAP | F3 within-bout variability | 430 | 196 | 0.77 | 0.77 | +0.003 (−0.006 to +0.012) | no | 0.552 |
| **Incident parkinsonism** | MAP | F4 bout-to-bout variability | 430 | 196 | 0.77 | 0.78 | +0.011 (−0.004 to +0.026) | no | 0.698 |
| **Incident parkinsonism** | MAP | F5 distribution shape and day-to-day variability | 430 | 196 | 0.77 | 0.79 | +0.018 (−0.003 to +0.038) | no | 0.629 |
| **Incident parkinsonism** | MAP | DLGI | 430 | 196 | 0.77 | 0.79 | +0.016 (−0.001 to +0.033) | no | 0.895 |
| **Incident parkinsonism** | MAP | Physical activity | 430 | 196 | 0.77 | 0.78 | +0.008 (−0.006 to +0.021) | no | 0.790 |
| **Incident parkinsonism** | MAP | All gait facets (joint) | 430 | 196 | 0.77 | 0.79 | +0.022 (+0.000 to +0.044) | no | |

| Outcome | Cohort | Measure | n | Events | c, covariates only | c, with measure | Change in c (95% CI) | q < 0.05 | Schoenfeld P |
|---|---|---|---|---|---|---|---|---|---|
| **Incident mobility disability** | MAP | F1 gait quantity | 504 | 235 | 0.69 | 0.71 | +0.019 (+0.005 to +0.033) | yes | <0.001 |
| **Incident mobility disability** | MAP | F2 gait bout characteristics | 504 | 235 | 0.69 | 0.74 | +0.053 (+0.031 to +0.074) | yes | <0.001 |
| **Incident mobility disability** | MAP | F3 within-bout variability | 504 | 235 | 0.69 | 0.70 | +0.014 (+0.000 to +0.028) | yes | 0.006 |
| **Incident mobility disability** | MAP | F4 bout-to-bout variability | 504 | 235 | 0.69 | 0.72 | +0.034 (+0.014 to +0.054) | yes | 0.017 |
| **Incident mobility disability** | MAP | F5 distribution shape and day-to-day variability | 504 | 235 | 0.69 | 0.75 | +0.057 (+0.032 to +0.079) | yes | 0.004 |
| **Incident mobility disability** | MAP | DLGI | 504 | 235 | 0.69 | 0.74 | +0.056 (+0.034 to +0.077) | yes | <0.001 |
| **Incident mobility disability** | MAP | Physical activity | 504 | 235 | 0.69 | 0.72 | +0.027 (+0.010 to +0.043) | yes | <0.001 |
| **Incident mobility disability** | MAP | All gait facets (joint) | 504 | 235 | 0.69 | 0.75 | +0.065 (+0.039 to +0.088) | yes | |
| **Incident cognitive impairment** | MAP | F1 gait quantity | 628 | 157 | 0.69 | 0.69 | −0.004 (−0.008 to +0.001) | no | 0.488 |
| **Incident cognitive impairment** | MAP | F2 gait bout characteristics | 628 | 157 | 0.69 | 0.71 | +0.015 (+0.001 to +0.030) | no | 0.498 |
| **Incident cognitive impairment** | MAP | F3 within-bout variability | 628 | 157 | 0.69 | 0.69 | −0.002 (−0.012 to +0.006) | no | 0.923 |
| **Incident cognitive impairment** | MAP | F4 bout-to-bout variability | 628 | 157 | 0.69 | 0.69 | −0.002 (−0.009 to +0.007) | no | 0.063 |
| **Incident cognitive impairment** | MAP | F5 distribution shape and day-to-day variability | 628 | 157 | 0.69 | 0.70 | +0.011 (−0.006 to +0.027) | no | 0.340 |
| **Incident cognitive impairment** | MAP | DLGI | 628 | 157 | 0.69 | 0.70 | +0.004 (−0.010 to +0.017) | no | 0.463 |
| **Incident cognitive impairment** | MAP | Physical activity | 628 | 157 | 0.69 | 0.69 | 0.000 (−0.012 to +0.011) | no | 0.813 |
| **Incident cognitive impairment** | MAP | All gait facets (joint) | 628 | 157 | 0.69 | 0.70 | +0.011 (−0.010 to +0.034) | no | |

**Supplementary Table 6. Correlation of the gait facets and the DLGI with clinic gait speed.** Baseline (first recording) values in the MAP participants with both measures; Pearson r, and partial r adjusted for age, sex and education. Clinic gait speed is the usual-pace walk over 8 feet.

| Measure | n | Pearson r | Partial r (age, sex, education) |
| --- | --- | --- | --- |
| **Gait quantity** | 945 | 0.44 | 0.34 |
| **Gait bout characteristics** | 945 | 0.60 | 0.48 |
| **Within-bout variability** | 945 | 0.43 | 0.36 |
| **Bout-to-bout variability** | 945 | 0.39 | 0.33 |
| **Distribution shape and day-to-day variability** | 945 | 0.57 | 0.48 |
| **DLGI** | 945 | 0.60 | 0.51 |

**Supplementary Table 7. Reciprocal incremental Cox models for the DLGI and clinic gait speed.** Cox models adjusted for age, sex, education, recording season, valid wear days and accelerometer device; HR per SD of better function; LR $P$ from the nested likelihood-ratio test; cross-validated Harrell's c before and after adding the measure, with bootstrap 95% CI and $P$ for the change (500 replicates rerunning the whole pipeline).

| Outcome (n/events) | Comparison | HR per SD (95% CI) | LR $P$ | Cross-validated c | Δc (95% CI) | Δc $P$ |
| --- | --- | --- | --- | --- | --- | --- |
| **All-cause mortality (865/258)** | DLGI added to clinic gait speed | 0.56 (0.47 to 0.66) | <0.001 | 0.744 to 0.765 | 0.021 (0.006 to 0.041) | 0.004 |
| **All-cause mortality (865/258)** | Clinic gait speed added to DLGI | 1.03 (0.88 to 1.22) | 0.70 | 0.767 to 0.765 | −0.002 (−0.008 to 0.003) | 0.34 |
| **Incident mobility disability (494/230)** | DLGI added to clinic gait speed | 0.69 (0.59 to 0.80) | <0.001 | 0.713 to 0.740 | 0.027 (0.005 to 0.049) | 0.004 |
| **Incident mobility disability (494/230)** | Clinic gait speed added to DLGI | 0.83 (0.71 to 0.96) | 0.01 | 0.730 to 0.740 | 0.010 (−0.005 to 0.026) | 0.23 |
| **Incident parkinsonism (409/191)** | DLGI added to clinic gait speed | 0.80 (0.67 to 0.96) | 0.02 | 0.774 to 0.781 | 0.006 (−0.007 to 0.020) | 0.48 |
| **Incident parkinsonism (409/191)** | Clinic gait speed added to DLGI | 0.83 (0.69 to 1.01) | 0.06 | 0.781 to 0.781 | 0.000 (−0.010 to 0.011) | 0.79 |
| **Incident cognitive impairment (604/149)** | DLGI added to clinic gait speed | 0.90 (0.73 to 1.12) | 0.37 | 0.699 to 0.698 | −0.001 (−0.014 to 0.008) | 0.54 |
| **Incident cognitive impairment (604/149)** | Clinic gait speed added to DLGI | 0.78 (0.62 to 0.98) | 0.03 | 0.695 to 0.698 | 0.003 (−0.012 to 0.020) | 0.91 |

**Supplementary Table 8. Prognostic information retained by the DLGI.** Each model includes age, sex, education and clinic gait speed, and summarizes daily-living gait as the DLGI, the five facet scores, or all daily-living gait features extracted from the recordings, the last in an elastic-net Cox model (covariates unpenalized) or a gradient-boosted survival model (XGBoost, Cox objective, Breslow baseline hazard). All preprocessing and tuning were done within training folds, tuning by inner three-fold cross-validation. Harrell's c, IPA and calibration slope are out-of-fold values for mortality at 5 years and mobility disability at 3 years, averaged over five repeats of five-fold cross-validation; differences are from the DLGI model, with 95% CIs from 200 participant bootstrap replicates rerunning the whole nested pipeline. *P* values for the two full-feature models are Holm-corrected across the four primary comparisons, those for the five facet scores unadjusted. IPA, index of prediction accuracy.

| Outcome (n/events) | Model | Cross-validated c | Δc (95% CI) | *P* | IPA | ΔIPA (95% CI) | Calibration slope |
|---|---|---|---|---|---|---|---|
| **All-cause mortality (865/258)** | DLGI | 0.765 | reference | | 0.237 | reference | 0.95 |
| **All-cause mortality (865/258)** | Five facet scores | 0.764 | −0.002 (−0.015 to 0.004) | 0.42 | 0.224 | −0.013 (−0.047 to 0.009) | 0.91 |
| **All-cause mortality (865/258)** | Elastic-net Cox, all gait features | 0.767 | 0.001 (−0.025 to 0.011) | >0.99 | 0.235 | −0.002 (−0.079 to 0.023) | 0.91 |
| **All-cause mortality (865/258)** | XGBoost, all gait features | 0.750 | −0.016 (−0.049 to 0.005) | 0.36 | 0.193 | −0.044 (−0.130 to 0.020) | 0.82 |
| **Incident mobility disability (494/230)** | DLGI | 0.744 | reference | | 0.244 | reference | 0.85 |
| **Incident mobility disability (494/230)** | Five facet scores | 0.748 | 0.003 (−0.017 to 0.016) | 0.92 | 0.237 | −0.007 (−0.044 to 0.028) | 0.78 |
| **Incident mobility disability (494/230)** | Elastic-net Cox, all gait features | 0.748 | 0.004 (−0.029 to 0.018) | >0.99 | 0.238 | −0.006 (−0.064 to 0.040) | 0.89 |
| **Incident mobility disability (494/230)** | XGBoost, all gait features | 0.737 | −0.007 (−0.053 to 0.023) | >0.99 | 0.224 | −0.020 (−0.165 to 0.053) | 0.54 |

**Supplementary Table 9. Incremental prognostic value of successive mobility measures.** Four nested Cox models were fitted for each outcome: demographics; plus physical activity; plus gait quantity; and plus gait bout characteristics (F2), within-bout variability (F3), bout-to-bout variability (F4) and distribution shape and day-to-day variability (F5). Models included device, valid wear days and recording season. Hazard ratios, likelihood-ratio tests and changes in cross-validated Harrell’s c are reported; q values for the final step were Benjamini–Hochberg corrected across the four outcomes. A further row per outcome re-enters the same final model with distribution shape and day-to-day variability last, after activity, gait quantity and the other three facets, to separate what it adds from what the facets add together; its q values are Benjamini–Hochberg corrected across the four outcomes.

| Outcome and model step | Hazard ratio per SD (95% CI) | Likelihood-ratio chi-square (df), *P* | Cross-validated c, change (95% CI), *P*, q |
| --- | --- | --- | --- |
| **All-cause mortality (n = 927, 305 events)** | | | |
| **+ physical activity** | 0.69 (0.59 to 0.79) | 28.3 (1), P < 0.001 | 0.740 to 0.749; +0.009 (−0.001 to +0.020); P = 0.09 |
| **+ gait quantity** | 0.62 (0.53 to 0.72) | 37.6 (1), P < 0.001 | 0.749 to 0.769; +0.019 (+0.008 to +0.031); P = 0.003 |
| **+ F2, F3, F4 and F5** | | 30.0 (4), P < 0.001 | 0.769 to 0.781; +0.013 (+0.004 to +0.022); P = 0.007, q = 0.01 |
| **Distribution shape and day-to-day variability entered last (1 df)** | 0.76 (0.59 to 0.98) | 4.3 (1), P = 0.04, q = 0.15 | 0.780 to 0.781; +0.001 (−0.002 to +0.004); P = 0.50 |
| **Incident parkinsonism (n = 430, 196 events)** | | | |
| **+ physical activity** | 0.77 (0.65 to 0.92) | 8.6 (1), P = 0.003 | 0.769 to 0.777; +0.008 (−0.006 to +0.021); P = 0.26 |
| **+ gait quantity** | 1.03 (0.85 to 1.24) | 0.1 (1), P = 0.78 | 0.777 to 0.776; −0.001 (−0.004 to +0.002); P = 0.51 |
| **+ F2, F3, F4 and F5** | | 31.0 (4), P < 0.001 | 0.776 to 0.792; +0.016 (−0.003 to +0.036); P = 0.12, q = 0.16 |
| **Distribution shape and day-to-day variability entered last (1 df)** | 0.81 (0.54 to 1.21) | 1.1 (1), P = 0.30, q = 0.30 | 0.793 to 0.792; −0.002 (−0.005 to +0.002); P = 0.38 |
| **Incident mobility disability (n = 504, 235 events)** | | | |
| **+ physical activity** | 0.72 (0.62 to 0.84) | 18.4 (1), P < 0.001 | 0.689 to 0.716; +0.027 (+0.010 to +0.043); P = 0.003 |
| **+ gait quantity** | 0.84 (0.71 to 0.99) | 4.6 (1), P = 0.03 | 0.716 to 0.719; +0.003 (−0.005 to +0.012); P = 0.44 |
| **+ F2, F3, F4 and F5** | | 33.2 (4), P < 0.001 | 0.719 to 0.755; +0.036 (+0.017 to +0.055); P < 0.001, q = 0.004 |
| **Distribution shape and day-to-day variability entered last (1 df)** | 0.80 (0.61 to 1.07) | 2.2 (1), P = 0.14, q = 0.21 | 0.754 to 0.755; +0.001 (−0.003 to +0.006); P = 0.56 |
| **Incident cognitive impairment (n = 628, 157 events)** | | | |
| **+ physical activity** | 0.81 (0.66 to 0.98) | 4.7 (1), P = 0.03 | 0.693 to 0.693; 0.000 (−0.012 to +0.011); P = 0.98 |
| **+ gait quantity** | 1.03 (0.84 to 1.26) | 0.1 (1), P = 0.78 | 0.693 to 0.692; 0.000 (−0.005 to +0.005); P = 0.89 |
| **+ F2, F3, F4 and F5** | | 14.8 (4), P = 0.005 | 0.692 to 0.700; +0.008 (−0.012 to +0.026); P = 0.41, q = 0.41 |
| **Distribution shape and day-to-day variability entered last (1 df)** | 0.76 (0.52 to 1.11) | 2.0 (1), P = 0.16, q = 0.21 | 0.699 to 0.700; +0.001 (−0.006 to +0.008); P = 0.70 |

**Supplementary Table 10. Pairwise comparisons of estimated trajectory breakpoint ages among the five gait facets, the DLGI and physical activity.** Pairwise differences in breakpoint age were estimated among these seven measures in the common NHANES complete-case sample (n = 7,502), accounting for the survey design. Positive values indicate a later breakpoint for the first versus the second measure. *P* values were Holm-corrected across all 21 comparisons.

| Measure A | Measure B | Breakpoint A | Breakpoint B | Difference (years) | 95% CI | *P* | *P* (Holm) |
|---|---|---|---|---|---|---|---|
| **F2 gait bout characteristics** | F3 within-bout variability | 51 | 68 | −17 | −19 to −13 | <0.01 | 0.19 |
| **F1 gait quantity** | F3 within-bout variability | 57 | 68 | −11 | −19 to −7 | <0.01 | 0.19 |
| **F3 within-bout variability** | F5 distribution shape and day-to-day variability | 68 | 51 | +17 | +13 to +22 | <0.01 | 0.19 |
| **F3 within-bout variability** | DLGI | 68 | 52 | +16 | +12 to +18 | <0.01 | 0.19 |
| **F3 within-bout variability** | Physical activity | 68 | 45 | +23 | +15 to +25 | <0.01 | 0.19 |
| **F1 gait quantity** | Physical activity | 57 | 45 | +12 | +1 to +16 | 0.02 | 0.30 |
| **DLGI** | Physical activity | 52 | 45 | +7 | +1 to +10 | 0.03 | 0.43 |
| **F3 within-bout variability** | F4 bout-to-bout variability | 68 | 52 | +16 | 0 to +32 | 0.06 | 0.85 |
| **F2 gait bout characteristics** | Physical activity | 51 | 45 | +6 | 0 to +9 | 0.10 | 1.00 |
| **F5 distribution shape and day-to-day variability** | DLGI | 51 | 52 | −1 | −3 to 0 | 0.13 | 1.00 |
| **F5 distribution shape and day-to-day variability** | Physical activity | 51 | 45 | +6 | −1 to +8 | 0.17 | 1.00 |
| **F2 gait bout characteristics** | DLGI | 51 | 52 | −1 | −3 to 0 | 0.29 | 1.00 |
| **F1 gait quantity** | F5 distribution shape and day-to-day variability | 57 | 51 | +6 | −1 to +10 | 0.30 | 1.00 |
| **F2 gait bout characteristics** | F1 gait quantity | 51 | 57 | −6 | −10 to +1 | 0.35 | 1.00 |
| **F4 bout-to-bout variability** | Physical activity | 52 | 45 | +7 | −14 to +23 | 0.36 | 1.00 |
| **F4 bout-to-bout variability** | F5 distribution shape and day-to-day variability | 52 | 51 | +1 | −15 to +17 | 0.50 | 1.00 |
| **F1 gait quantity** | DLGI | 57 | 52 | +5 | −3 to +9 | 0.60 | 1.00 |
| **F2 gait bout characteristics** | F4 bout-to-bout variability | 51 | 52 | −1 | −17 to +16 | 0.60 | 1.00 |
| **F1 gait quantity** | F4 bout-to-bout variability | 57 | 52 | +5 | −12 to +21 | 0.75 | 1.00 |
| **F4 bout-to-bout variability** | DLGI | 52 | 52 | 0 | −16 to +15 | 0.80 | 1.00 |
| **F2 gait bout characteristics** | F5 distribution shape and day-to-day variability | 51 | 51 | 0 | −1 to +1 | 0.83 | 1.00 |

**Supplementary Table 11. Differences between super-movers and their age peers at the qualifying visit and during follow-up.** Group differences and differences in annual change were estimated with linear mixed-effects models and expressed in SD units. For the wrist measures and global cognition, higher scores indicate better function and a positive difference favors super-movers. Parkinsonian signs and mobility disability are reported on their original scales, where higher scores indicate worse function, so for those two measures a negative difference favors super-movers in both columns. Mobility disability enters as the continuous Rosow-Breslau sum rather than the derived binary, so it is directly comparable with parkinsonian signs. Wrist measures were adjusted for age, sex, education, accelerometer device, valid wear days and recording season, and clinical measures for age, sex and education. Wrist measures were estimated on the 709 participants scorable on every wrist measure. *P* values are two-sided and unadjusted; with Benjamini-Hochberg correction across the five exploratory wrist measures (F3–F5, physical activity and the DLGI), every difference at the qualifying visit remained significant ($q \leq 0.001$) and no difference in annual change was ($q \geq 0.29$).

| Measure | Category | N | Super-movers | Difference at qualifying visit | 95% CI | *P* value | Difference in annual change | 95% CI | *P* value |
|---|---|---|---|---|---|---|---|---|---|
| **F1 gait quantity** | Gait facet | 709 | 41 | +0.38 | +0.11 to +0.64 | 0.005 | −0.005 | −0.058 to +0.048 | 0.85 |
| **F2 gait bout characteristics** | Gait facet | 709 | 41 | +0.48 | +0.23 to +0.73 | <0.001 | +0.023 | −0.033 to +0.080 | 0.42 |
| **F3 within-bout variability** | Gait facet | 709 | 41 | +0.52 | +0.24 to +0.80 | <0.001 | −0.016 | −0.091 to +0.058 | 0.67 |
| **F4 bout-to-bout variability** | Gait facet | 709 | 41 | +0.53 | +0.26 to +0.80 | <0.001 | −0.057 | −0.121 to +0.007 | 0.08 |
| **F5 distribution shape and day-to-day variability** | Gait facet | 709 | 41 | +0.63 | +0.36 to +0.90 | <0.001 | −0.027 | −0.087 to +0.032 | 0.37 |
| **Physical activity** | Non-gait measure | 709 | 41 | +0.46 | +0.21 to +0.72 | <0.001 | −0.038 | −0.086 to +0.010 | 0.12 |
| **DLGI (weighted F1-F5)** | Summary index | 709 | 41 | +0.64 | +0.36 to +0.91 | <0.001 | −0.017 | −0.078 to +0.044 | 0.59 |
| **Global cognition** | Clinical | 710 | 41 | +0.26 | −0.03 to +0.55 | 0.08 | +0.008 | −0.060 to +0.075 | 0.82 |
| **Parkinsonian signs (higher = worse)** | Clinical | 639 | 37 | −0.68 | −1.01 to −0.36 | <0.001 | +0.088 | −0.005 to +0.181 | 0.06 |
| **Mobility disability (higher = worse)** | Clinical | 710 | 41 | −0.53 | −0.81 to −0.25 | <0.001 | −0.040 | −0.114 to +0.034 | 0.29 |

**Supplementary Table 12. Facet discrimination when each facet keeps enough components to capture 80% of its variance.** The manuscript represents each facet by its first principal component, which captures 79.9% of gait quantity but only 25% of distribution shape and day-to-day variability. Here each facet instead keeps the smallest number of components reaching 80% of its baseline variance, prespecified per facet and held fixed across folds. Loadings are fitted within each training fold and applied to the held-out fold, so no held-out participant contributes to the rotation that scores them. Both columns use the same folds, the same samples and the same covariates, and the change is paired on the same out-of-fold predictions. Cross-validation accounts for overfitting from additional components, so the two columns remain comparable despite differing degrees of freedom.

| Outcome and facet | Components | Cross-validated c, one component | Cross-validated c, components to 80% variance | Change (95% CI), *P* |
| --- | --- | --- | --- | --- |
| **All-cause mortality (n = 927, 305 events)** | | | | |
| **F1 gait quantity** | 2 of 7 | 0.767 | 0.768 | +0.001 (−0.002 to +0.004), P = 0.69 |
| **F2 gait bout characteristics** | 5 of 24 | 0.770 | 0.777 | +0.007 (−0.002 to +0.016), P = 0.15 |
| **F3 within-bout variability** | 2 of 5 | 0.763 | 0.762 | −0.001 (−0.003 to +0.001), P = 0.40 |
| **F4 bout-to-bout variability** | 5 of 10 | 0.763 | 0.771 | +0.008 (+0.000 to +0.016), P = 0.051 |
| **F5 distribution shape and day-to-day variability** | 7 of 24 | 0.775 | 0.775 | 0.000 (−0.006 to +0.006), P = 0.95 |
| **Incident parkinsonism (n = 430, 196 events)** | | | | |
| **F1 gait quantity** | 2 of 7 | 0.771 | 0.768 | −0.004 (−0.009 to +0.001), P = 0.14 |
| **F2 gait bout characteristics** | 5 of 24 | 0.788 | 0.794 | +0.006 (−0.004 to +0.017), P = 0.25 |
| **F3 within-bout variability** | 2 of 5 | 0.772 | 0.771 | −0.001 (−0.004 to +0.002), P = 0.61 |
| **F4 bout-to-bout variability** | 5 of 10 | 0.780 | 0.789 | +0.009 (−0.007 to +0.025), P = 0.27 |
| **F5 distribution shape and day-to-day variability** | 7 of 24 | 0.785 | 0.787 | +0.002 (−0.013 to +0.015), P = 0.82 |
| **Incident mobility disability (n = 504, 235 events)** | | | | |
| **F1 gait quantity** | 2 of 7 | 0.707 | 0.707 | 0.000 (−0.009 to +0.008), P = 0.91 |
| **F2 gait bout characteristics** | 5 of 24 | 0.740 | 0.741 | +0.001 (−0.009 to +0.011), P = 0.85 |
| **F3 within-bout variability** | 2 of 5 | 0.703 | 0.709 | +0.005 (−0.001 to +0.012), P = 0.10 |
| **F4 bout-to-bout variability** | 5 of 10 | 0.719 | 0.736 | +0.018 (0.000 to +0.036), P = 0.06 |
| **F5 distribution shape and day-to-day variability** | 7 of 24 | 0.726 | 0.749 | +0.023 (+0.007 to +0.040), P = 0.004 |
| **Incident cognitive impairment (n = 628, 157 events)** | | | | |
| **F1 gait quantity** | 2 of 7 | 0.689 | 0.693 | +0.004 (−0.004 to +0.013), P = 0.37 |
| **F2 gait bout characteristics** | 5 of 24 | 0.708 | 0.708 | +0.001 (−0.012 to +0.013), P = 0.91 |
| **F3 within-bout variability** | 2 of 5 | 0.691 | 0.689 | −0.002 (−0.005 to +0.003), P = 0.42 |
| **F4 bout-to-bout variability** | 5 of 10 | 0.692 | 0.702 | +0.010 (−0.005 to +0.026), P = 0.23 |
| **F5 distribution shape and day-to-day variability** | 7 of 24 | 0.702 | 0.696 | −0.006 (−0.017 to +0.004), P = 0.22 |

**Supplementary Table 13. Facet scores built with equal weights or from the second principal component.** Each facet is scored three ways: by its first principal component (PC1; primary), by an equal-weighted mean of its standardized metrics, each signed by its first-component loading, and by its second principal component (PC2), oriented positively with clinic gait speed. The DLGI is shown for the first-component and equal-weight scores. r is the baseline correlation between the equal-weight and primary scores. Slopes are within-person annual changes in baseline SD units, with 95% confidence intervals, from the random-slope models of Fig. 2. Mortality hazard ratios are per 1 SD higher score, with 95% confidence intervals, from Cox models with the participants and covariates of Table 2.

| Measure | r, equal weights vs PC1 | Slope, PC1 | Slope, equal weights | Slope, PC2 | Mortality HR, PC1 | Mortality HR, equal weights | Mortality HR, PC2 |
| --- | --- | --- | --- | --- | --- | --- | --- |
| **F1 gait quantity** | 1.00 | −0.133 (−0.152 to −0.115) | −0.132 (−0.151 to −0.114) | −0.049 (−0.073 to −0.025) | 0.57 (0.50–0.66) | 0.58 (0.50–0.67) | 0.95 (0.85–1.06) |
| **F2 gait bout characteristics** | 0.99 | −0.142 (−0.160 to −0.125) | −0.134 (−0.151 to −0.116) | −0.059 (−0.085 to −0.032) | 0.59 (0.52–0.67) | 0.61 (0.54–0.70) | 0.83 (0.74–0.93) |
| **F3 within-bout variability** | 0.99 | −0.123 (−0.147 to −0.098) | −0.118 (−0.143 to −0.093) | −0.028 (−0.052 to −0.005) | 0.69 (0.61–0.78) | 0.68 (0.60–0.78) | 1.01 (0.92–1.12) |
| **F4 bout-to-bout variability** | 0.98 | −0.122 (−0.144 to −0.099) | −0.120 (−0.143 to −0.098) | −0.099 (−0.121 to −0.078) | 0.66 (0.58–0.74) | 0.68 (0.60–0.77) | 0.85 (0.76–0.94) |
| **F5 distribution shape and day-to-day variability** | 0.98 | −0.142 (−0.161 to −0.122) | −0.142 (−0.162 to −0.122) | −0.040 (−0.065 to −0.015) | 0.58 (0.52–0.66) | 0.57 (0.50–0.64) | 0.90 (0.82–0.99) |
| **DLGI** | 1.00 | −0.163 (−0.182 to −0.144) | −0.161 (−0.179 to −0.142) | – | 0.54 (0.48–0.62) | 0.53 (0.46–0.61) | – |

**Supplementary Table 14. Within-person slopes estimated with and without the participants recorded once.** The primary models use all 1,011 participants who can be scored on every wrist-derived measure (Extended Data Fig. 1); the within-person slope itself is informed by the 648 of them with two or more recordings, while a participant recorded once contributes to the intercept, the covariate coefficients and the variance components. This table refits every model on those 648 participants alone. The estimator, the covariates and the facet and physical activity scores are unchanged; the baseline standard deviation that defines the unit is recomputed within the restricted sample. Slopes are in baseline SD per year. No slope moves by more than 0.007 SD per year, and no gait facet or the DLGI is shallower on the restricted sample (four facets and the DLGI are slightly steeper, bout-to-bout variability is unchanged), so including the participants recorded once does not overstate the rate of decline. Differences are computed from unrounded slopes.

| Measure | Slope, all 1,011 participants (95% CI) | Slope, 648 with two or more recordings (95% CI) | Difference |
| --- | --- | --- | --- |
| **F1 gait quantity** | −0.133 (−0.152 to −0.115) | −0.138 (−0.158 to −0.119) | −0.005 |
| **F2 gait bout characteristics** | −0.142 (−0.160 to −0.125) | −0.143 (−0.162 to −0.125) | −0.001 |
| **F3 within-bout variability** | −0.123 (−0.147 to −0.098) | −0.126 (−0.153 to −0.099) | −0.003 |
| **F4 bout-to-bout variability** | −0.122 (−0.144 to −0.099) | −0.122 (−0.146 to −0.097) | +0.000 |
| **F5 distribution shape and day-to-day variability** | −0.142 (−0.161 to −0.122) | −0.145 (−0.167 to −0.123) | −0.004 |
| **Physical activity** | −0.101 (−0.120 to −0.083) | −0.097 (−0.117 to −0.078) | +0.004 |
| **DLGI** | −0.163 (−0.182 to −0.144) | −0.169 (−0.190 to −0.148) | −0.007 |

**Supplementary Table 15. Incident-outcome hazard ratios under the two onset definitions.** The primary analysis dates onset at the first evaluation meeting criteria that is confirmed at the next annual evaluation or is the participant's final evaluation, so an isolated single-visit crossing leaves the participant at risk; the sensitivity analysis dates it at the first evaluation meeting criteria, whatever follows. The at-risk set is the same under both rules, so each outcome has one n and two event counts, given in the outcome heading as confirmed versus first crossing. The looser rule added 15% more parkinsonism cases, 19% more mobility disability and 21% more cognitive impairment. Hazard ratios are per 1 SD higher score from Cox models adjusted for age, sex, education, valid wear days, recording season and accelerometer device, as in Table 2, and no hazard ratio moves by more than 0.06. On every gait facet and on the DLGI the parkinsonism hazard ratios move slightly further from 1 under the looser rule rather than closer to it, so the weaker parkinsonism associations are not an artifact of requiring confirmation.

| Outcome | Measure | Hazard ratio, confirmed onset (95% CI) | Hazard ratio, first crossing (95% CI) | Difference |
|---|---|---|---|---|
| **Incident parkinsonism (n = 430; 196 vs 225 events)** | F1 gait quantity | 0.92 (0.78 to 1.10) | 1.00 (0.85 to 1.17) | +0.08 |
| **Incident parkinsonism (n = 430; 196 vs 225 events)** | F2 gait bout characteristics | 0.61 (0.52 to 0.72) | 0.66 (0.56 to 0.77) | +0.04 |
| **Incident parkinsonism (n = 430; 196 vs 225 events)** | F3 within-bout variability | 0.88 (0.75 to 1.03) | 0.88 (0.76 to 1.02) | +0.01 |
| **Incident parkinsonism (n = 430; 196 vs 225 events)** | F4 bout-to-bout variability | 0.77 (0.66 to 0.91) | 0.78 (0.67 to 0.90) | +0.00 |
| **Incident parkinsonism (n = 430; 196 vs 225 events)** | F5 distribution shape and day-to-day variability | 0.66 (0.56 to 0.77) | 0.68 (0.59 to 0.79) | +0.03 |
| **Incident parkinsonism (n = 430; 196 vs 225 events)** | Physical activity | 0.77 (0.65 to 0.92) | 0.78 (0.66 to 0.92) | +0.01 |
| **Incident parkinsonism (n = 430; 196 vs 225 events)** | DLGI | 0.71 (0.61 to 0.83) | 0.74 (0.64 to 0.86) | +0.03 |
| **Incident mobility disability (n = 504; 235 vs 279 events)** | F1 gait quantity | 0.76 (0.66 to 0.88) | 0.74 (0.65 to 0.85) | −0.02 |
| **Incident mobility disability (n = 504; 235 vs 279 events)** | F2 gait bout characteristics | 0.64 (0.56 to 0.74) | 0.66 (0.58 to 0.76) | +0.02 |
| **Incident mobility disability (n = 504; 235 vs 279 events)** | F3 within-bout variability | 0.80 (0.70 to 0.92) | 0.85 (0.75 to 0.97) | +0.05 |
| **Incident mobility disability (n = 504; 235 vs 279 events)** | F4 bout-to-bout variability | 0.71 (0.62 to 0.81) | 0.74 (0.65 to 0.83) | +0.03 |
| **Incident mobility disability (n = 504; 235 vs 279 events)** | F5 distribution shape and day-to-day variability | 0.63 (0.54 to 0.72) | 0.66 (0.58 to 0.75) | +0.04 |
| **Incident mobility disability (n = 504; 235 vs 279 events)** | Physical activity | 0.72 (0.62 to 0.84) | 0.71 (0.62 to 0.82) | −0.01 |
| **Incident mobility disability (n = 504; 235 vs 279 events)** | DLGI | 0.63 (0.55 to 0.72) | 0.66 (0.58 to 0.74) | +0.03 |
| **Incident cognitive impairment (n = 628; 157 vs 190 events)** | F1 gait quantity | 0.95 (0.79 to 1.15) | 1.00 (0.85 to 1.19) | +0.05 |
| **Incident cognitive impairment (n = 628; 157 vs 190 events)** | F2 gait bout characteristics | 0.73 (0.61 to 0.87) | 0.75 (0.64 to 0.88) | +0.03 |
| **Incident cognitive impairment (n = 628; 157 vs 190 events)** | F3 within-bout variability | 0.87 (0.74 to 1.02) | 0.91 (0.78 to 1.06) | +0.04 |
| **Incident cognitive impairment (n = 628; 157 vs 190 events)** | F4 bout-to-bout variability | 0.89 (0.75 to 1.05) | 0.90 (0.78 to 1.05) | +0.02 |
| **Incident cognitive impairment (n = 628; 157 vs 190 events)** | F5 distribution shape and day-to-day variability | 0.74 (0.62 to 0.87) | 0.75 (0.64 to 0.88) | +0.02 |
| **Incident cognitive impairment (n = 628; 157 vs 190 events)** | Physical activity | 0.81 (0.66 to 0.98) | 0.82 (0.69 to 0.97) | +0.01 |
| **Incident cognitive impairment (n = 628; 157 vs 190 events)** | DLGI | 0.78 (0.66 to 0.93) | 0.82 (0.70 to 0.96) | +0.03 |

**Supplementary Table 16. Hazard ratios re-estimated within follow-up periods.** Each row refits the Table 2 model on the same participants, covariates and standardization, with the hazard ratio of the measure allowed to differ between three follow-up periods defined by the tertiles of that outcome's event times, so that each period carries about a third of the events; covariate effects are held constant. Periods, in years from the first recording: all-cause mortality 0 to 2.7, 2.7 to 5.1 and 5.1 to 8.0; incident parkinsonism 0 to 2.0, 2.0 to 6.0 and 6.0 to 8.0; incident mobility disability 0 to 1.0, 1.0 to 4.0 and 4.0 to 8.0; incident cognitive impairment 0 to 3.0, 3.0 to 4.0 and 4.0 to 8.0. Hazard ratios are per baseline SD with 95% confidence intervals. P tests equality of the three period hazard ratios by likelihood-ratio test with 2 degrees of freedom; q is Benjamini-Hochberg corrected within outcome.

| Outcome | Measure | Overall HR | HR, early period | HR, middle period | HR, late period | P (q) for equality |
| --- | --- | --- | --- | --- | --- | --- |
| **All-cause mortality** | DLGI | 0.54 | 0.50 (0.41–0.62) | 0.48 (0.39–0.59) | 0.68 (0.55–0.85) | 0.04 (0.07) |
| **All-cause mortality** | Gait quantity | 0.57 | 0.52 (0.41–0.67) | 0.48 (0.38–0.61) | 0.73 (0.58–0.92) | 0.03 (0.07) |
| **All-cause mortality** | Gait bout characteristics | 0.59 | 0.56 (0.46–0.68) | 0.52 (0.42–0.63) | 0.73 (0.58–0.91) | 0.047 (0.07) |
| **All-cause mortality** | Within-bout variability | 0.69 | 0.64 (0.52–0.77) | 0.59 (0.48–0.73) | 0.92 (0.73–1.16) | 0.01 (0.06) |
| **All-cause mortality** | Bout-to-bout variability | 0.66 | 0.62 (0.51–0.76) | 0.62 (0.51–0.77) | 0.74 (0.59–0.93) | 0.42 (0.51) |
| **All-cause mortality** | Distribution shape and day-to-day variability | 0.58 | 0.55 (0.46–0.67) | 0.58 (0.47–0.70) | 0.64 (0.51–0.80) | 0.59 (0.59) |
| **Incident parkinsonism** | DLGI | 0.71 | 0.70 (0.56–0.87) | 0.77 (0.60–0.97) | 0.58 (0.38–0.88) | 0.51 (0.98) |
| **Incident parkinsonism** | Gait quantity | 0.92 | 0.81 (0.62–1.05) | 1.11 (0.86–1.44) | 0.81 (0.53–1.24) | 0.16 (0.49) |
| **Incident parkinsonism** | Gait bout characteristics | 0.61 | 0.57 (0.44–0.73) | 0.63 (0.50–0.80) | 0.65 (0.45–0.93) | 0.77 (0.98) |
| **Incident parkinsonism** | Within-bout variability | 0.88 | 0.80 (0.63–1.02) | 1.06 (0.83–1.36) | 0.66 (0.43–1.00) | 0.09 (0.49) |
| **Incident parkinsonism** | Bout-to-bout variability | 0.77 | 0.78 (0.61–0.99) | 0.76 (0.60–0.96) | 0.80 (0.53–1.21) | 0.98 (0.98) |
| **Incident parkinsonism** | Distribution shape and day-to-day variability | 0.66 | 0.68 (0.54–0.87) | 0.65 (0.51–0.81) | 0.61 (0.41–0.91) | 0.87 (0.98) |
| **Incident mobility disability** | DLGI | 0.63 | 0.48 (0.39–0.58) | 0.69 (0.56–0.85) | 0.89 (0.66–1.20) | <0.001 (0.002) |
| **Incident mobility disability** | Gait quantity | 0.76 | 0.55 (0.43–0.71) | 0.77 (0.61–0.97) | 1.08 (0.84–1.38) | 0.001 (0.002) |
| **Incident mobility disability** | Gait bout characteristics | 0.64 | 0.43 (0.34–0.54) | 0.69 (0.55–0.87) | 0.85 (0.66–1.10) | <0.001 (<0.001) |
| **Incident mobility disability** | Within-bout variability | 0.80 | 0.60 (0.48–0.76) | 0.90 (0.73–1.11) | 1.03 (0.77–1.38) | 0.006 (0.009) |
| **Incident mobility disability** | Bout-to-bout variability | 0.71 | 0.56 (0.45–0.69) | 0.79 (0.64–0.98) | 0.87 (0.66–1.16) | 0.02 (0.02) |
| **Incident mobility disability** | Distribution shape and day-to-day variability | 0.63 | 0.51 (0.42–0.63) | 0.66 (0.53–0.81) | 0.80 (0.60–1.07) | 0.03 (0.03) |
| **Incident cognitive impairment** | DLGI | 0.78 | 0.79 (0.63–0.99) | 0.87 (0.60–1.26) | 0.71 (0.51–0.97) | 0.69 (0.92) |
| **Incident cognitive impairment** | Gait quantity | 0.95 | 0.87 (0.68–1.11) | 1.25 (0.83–1.87) | 0.96 (0.69–1.34) | 0.29 (0.88) |
| **Incident cognitive impairment** | Gait bout characteristics | 0.73 | 0.74 (0.59–0.92) | 0.74 (0.52–1.06) | 0.69 (0.50–0.94) | 0.92 (0.92) |
| **Incident cognitive impairment** | Within-bout variability | 0.87 | 0.84 (0.68–1.04) | 1.00 (0.69–1.44) | 0.85 (0.62–1.17) | 0.70 (0.92) |
| **Incident cognitive impairment** | Bout-to-bout variability | 0.89 | 1.00 (0.80–1.24) | 0.88 (0.61–1.27) | 0.72 (0.54–0.96) | 0.22 (0.88) |
| **Incident cognitive impairment** | Distribution shape and day-to-day variability | 0.74 | 0.76 (0.61–0.94) | 0.75 (0.51–1.11) | 0.68 (0.50–0.94) | 0.86 (0.92) |
